# Genetic regulation of the plasma proteome is largely stable during acute COVID-19

**DOI:** 10.64898/2026.12.22.26371308

**Authors:** Chen-Yang Su

**Affiliations:** Department of Biomedical Data Science, Stanford University, Stanford, CA, USA

## Abstract

Whether acute infection modifies the genetic regulation of circulating proteins is largely unknown. Here we measured 4,894 plasma proteins in 747 participants contributing 810 blood draws to the Biobanque Québécoise de la COVID-19, including individuals of European and African genetic ancestry. We classified blood draws as infectious or non-infectious and performed proteome-wide pQTL mapping across infection status and ancestry. In European ancestry participants, we identified 135 and 254 independent lead pQTLs in infectious and non-infectious blood draws, respectively, and 124 of the 135 proteins (91.9%) with a pQTL in infectious draws also had one in non-infectious draws. Effect size heterogeneity testing against deCODE prioritized 20 candidate context-dependent pQTLs, 19 of which colocalized with deCODE signals, indicating shared causal variants at most loci. Within BQC19, RARRES1 was the only protein whose genetic association (rs9864589) was significantly modified by infection status after Bonferroni correction, whereas 15 of the 20 prioritized proteins differed in abundance by infection status. These findings suggest that acute COVID-19 more strongly affects circulating protein abundance than pQTL effects, with RARRES1 emerging as the clearest candidate for infection-dependent genetic regulation.

## Introduction

Severe acute respiratory syndrome coronavirus 2 (SARS-CoV-2) causes outcomes ranging from asymptomatic infection to death. This variation is partly inherited, as the COVID-19 Host Genetics Initiative mapped common variants associated with increased risk of severe disease^1^. Circulating proteins capture systemic changes during COVID-19 and may help identify biological pathways and therapeutic targets relevant to disease severity^2–6^.

The human genome comprises close to 20,000 protein-coding genes^7^, influencing processes related to diseases and health states. Certain proteins may act as intermediate phenotypes between genes and disease and circulating proteins are attractive therapeutic targets and biomarkers because they can be measured in blood^8^. Large-scale aptamer-based proteomic platforms, including the SomaLogic SomaScan assay, now enable measurement of thousands of circulating proteins in epidemiologic cohorts. These technologies have supported plasma proteome-wide genetic studies that identify protein quantitative trait loci (pQTLs), which are genetic variants associated with circulating protein levels.

One way to assess how host genetic variation influences the circulating proteome during infection is through pQTL mapping. pQTLs have been identified in several plasma proteomic studies^2,9–11^ and have informed the interpretation of many complex traits^12–18^. However, most pQTL studies have been performed in population-based or disease cohorts without directly testing whether genetic effects on protein levels differ during acute infection. Whether pQTL effects are largely stable across infection status, or whether selected loci show context-dependent regulation during infection, remains unclear. Studying these differences may help clarify how inherited variation influences changes in circulating proteins during infection.

In this study, we measured 4,894 plasma proteins using the SomaScan version 4 aptamer-based multiplex protein assay^19^ in 747 unique participants and 810 blood draws from the Biobanque Québécoise de la COVID-19 (BQC19), a biobank in Québec, Canada. Blood draws from European (EUR) and African (AFR) participants were classified as infectious or non-infectious, allowing us to compare genetic effects on circulating protein levels across infection status and ancestry. We performed proteome-wide pQTL mapping and effect size heterogeneity analyses to investigate whether genetic regulation of the circulating proteome differs during infection.

## Results

### Study participants

We used the SomaScan (version 4) aptamer-based multiplex protein assay^19^ to measure plasma protein levels. A list of SomaScan targets and their detailed annotations can be found in **Supplementary Table 1**, and the corresponding dictionary can be found in **Supplementary Table 2**. We quantified 4,894 plasma proteins in 747 unique participants in the Biobanque Québécoise de la COVID-19 (BQC19) cohort, a biobank in Québec, Canada, set up to collect biological samples from individuals with severe and non-severe COVID-19 (**Table 1**). As a note, later sections of this paper from here on refer to SomaLogic aptamers that target proteins as “proteins” for simplicity.

**Table 1.**
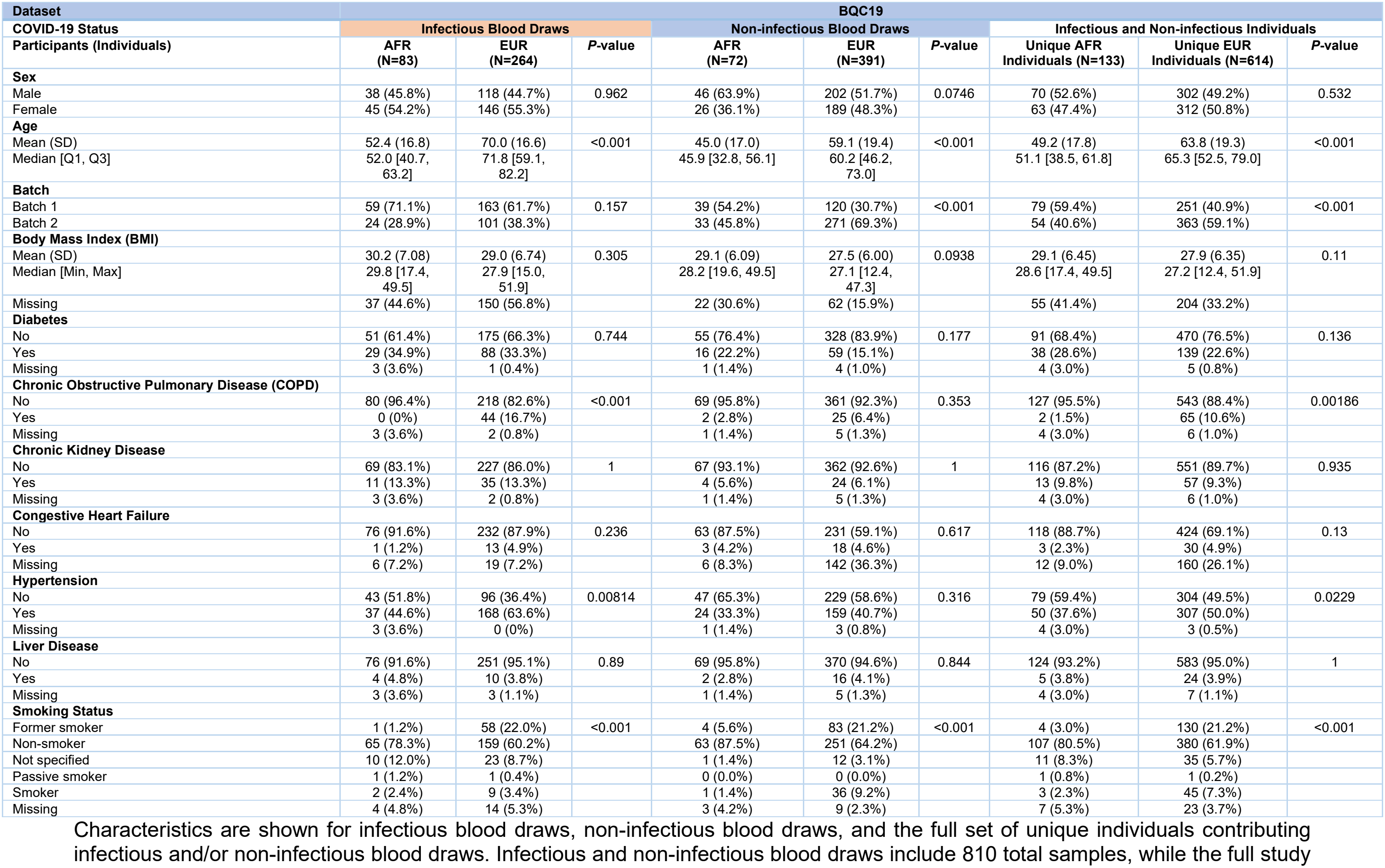
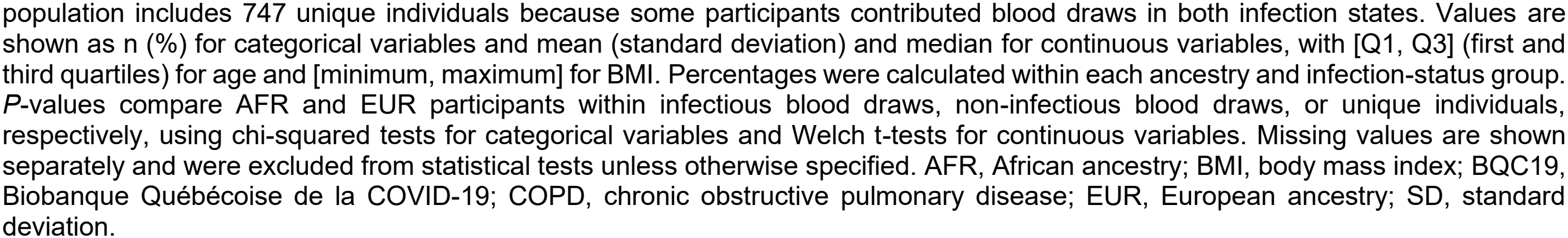
Demographic and clinical characteristics of BQC19 infectious and non-infectious blood draws by genetic ancestry.

In this study, blood draws from individuals of EUR and AFR genetic ancestry were categorized as “infectious” or “non-infectious” to describe if the proteins were measured during infections or not. Criteria for these categories are defined in the **Methods** and shown in **Supplementary Figure 1**. In total, our study included 614 EUR individuals and 133 AFR individuals comprising a total of 747 unique individuals with 810 blood draws (**Table 1**). Of these, 41 EUR and 22 AFR individuals contributed one draw in each infection state. Within infectious blood draws, 264 draws were from EUR while 83 draws were from AFR. Infectious EUR blood draws were from individuals with a mean age of 70.0 years, standard deviation (s.d.) of 16.6 years, and 55.3% were female. Infectious AFR blood draws were from individuals with a mean age of 52.4 years (s.d. = 16.8 years) and 54.2% were female. Within non-infectious blood draws, 391 draws were from EUR, and 72 draws were from AFR. Non-infectious EUR blood draws were from individuals with a mean age of 59.1 years (s.d. = 19.4 years) and 48.3% were female. Non-infectious AFR blood draws were from individuals with a mean age of 45.0 years (s.d. = 17.0 years) and 36.1% were female. Other characteristics including body mass index (BMI) and presence of comorbidities such as diabetes, chronic obstructive pulmonary disease (COPD), chronic kidney disease, congestive heart failure, hypertension, liver disease, as well as smoking status were collected from these individuals providing blood draws for this study (**Table 1**).

### Association of genetic variants with protein levels

We tested plasma protein levels for association with genetic variants imputed to the Trans-Omics for Precision Medicine (TOPMed) reference panel, in infectious and non-infectious samples from EUR and AFR individuals. **Figure 1** gives an overview of the study.

**Figure 1.**
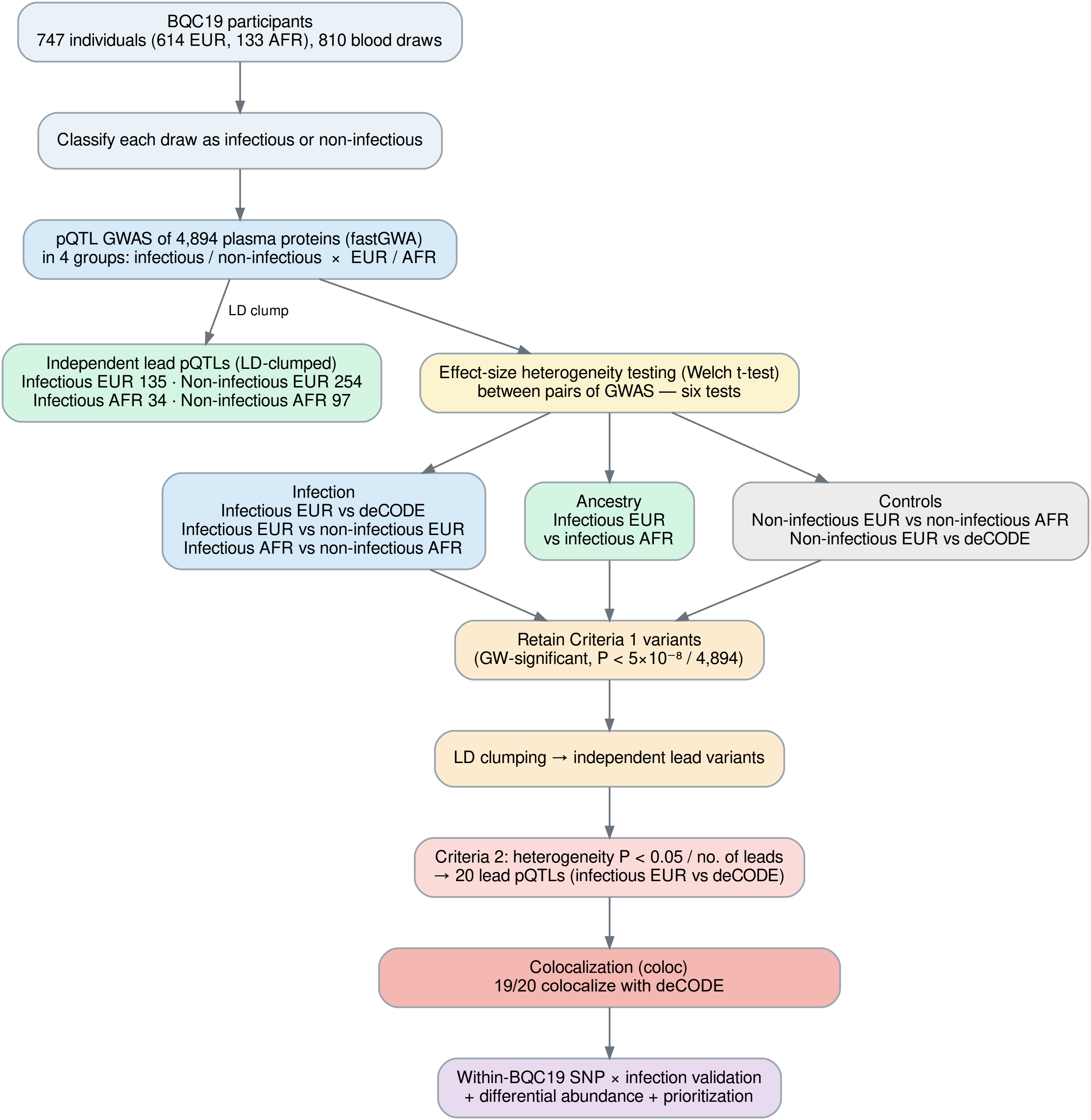
Study design. Overview of the study. Plasma proteins were measured in 747 BQC19 participants, including 614 individuals of European ancestry and 133 individuals of African ancestry, contributing 810 blood draws. Blood draws were classified as infectious or non-infectious according to the criteria shown in **Supplementary Figure 1**. Proteome-wide pQTL genome-wide association analyses were performed in four groups defined by infection status and genetic ancestry. Independent lead pQTLs were identified by LD clumping and classified as *cis* or *trans*. Pairwise effect size heterogeneity tests were then performed across infection status, ancestry, and external cohort comparisons, followed by LD clumping, Criteria 2 filtering, colocalization, and within-cohort validation analyses. EUR, European ancestry; AFR, African ancestry; pQTL, protein quantitative trait locus.

We performed genome-wide association analyses of the 4,894 proteins in infectious EUR, non-infectious EUR, infectious AFR, and non-infectious AFR. Each aptamer was mapped to its target gene and transcription start site (TSS) (**Supplementary Tables 3–5**). Genome-wide significant variants were defined as protein quantitative trait loci (pQTLs) if they reached *P* < 5 × 10^-8^ / 4,894, corresponding to a Bonferroni correction across the 4,894 proteins, hereafter Criteria 1; this threshold is conservative because it assumes the protein association tests are independent. A pQTL was *cis*-acting if it lay within 1 Mb of the protein-coding gene’s transcription start site (TSS) and trans-acting otherwise^20^. To resolve independent signals, we LD clumped each GWAS using in-sample genotypes as the linkage disequilibrium reference (*r*^2^ < 0.001; 10 Mb window); the lead pQTLs are mapped genome-wide in **Figure 2** and their allele-frequency, effect-size, and distance-to-TSS properties shown in **Figure 3**.

**Figure 2.**
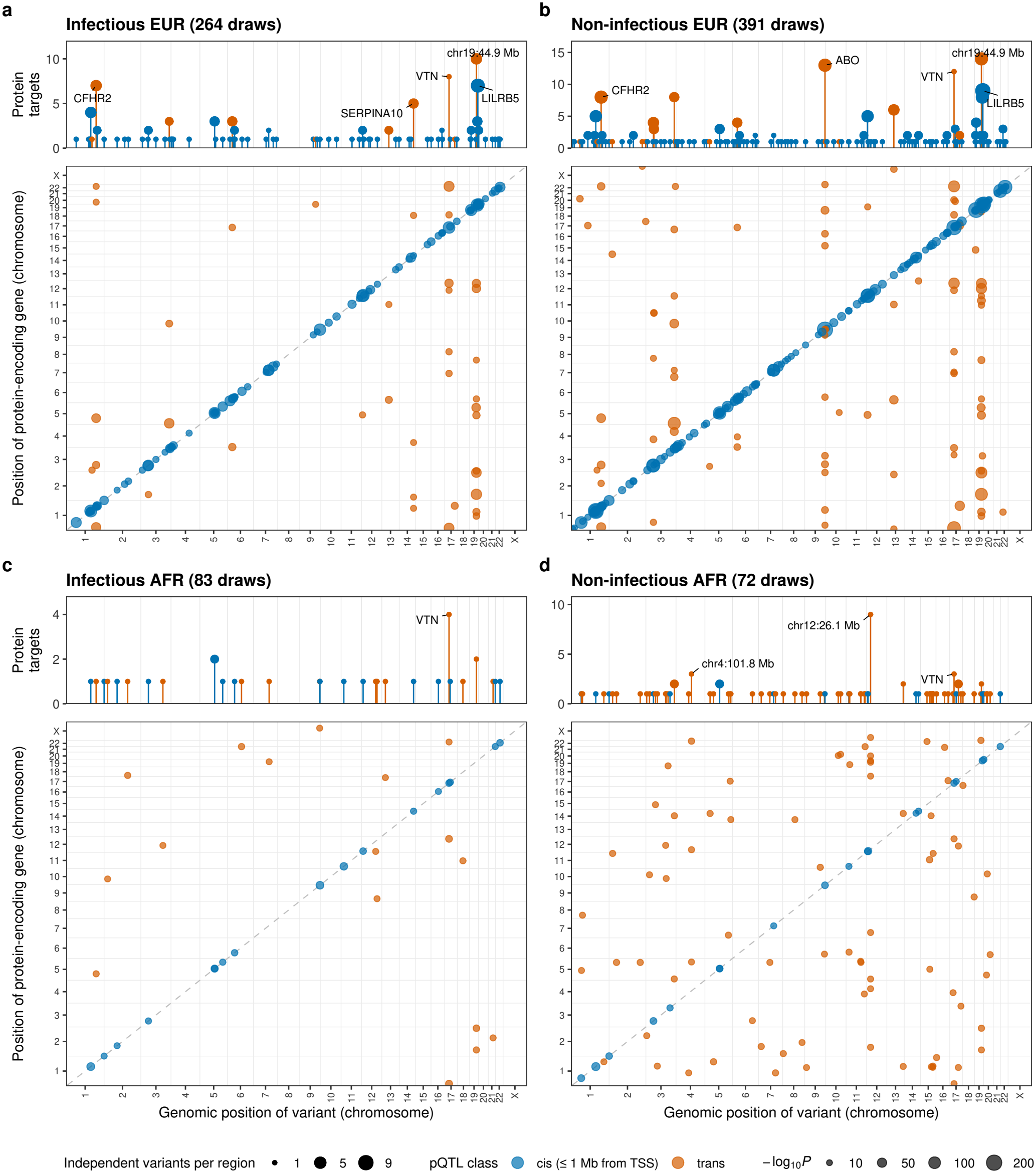
Genomic distribution of independent lead pQTLs. Genomic maps of independent lead pQTLs are shown for infectious EUR (a), non-infectious EUR (b), infectious AFR (c), and non-infectious AFR (d) analyses. In each panel, the lower scatter plot shows the genomic position of each lead variant on the x-axis and the genomic position of the corresponding protein-coding gene on the y-axis. Points are colored by pQTL class, with *cis*-pQTLs defined as variants within 1 Mb of the gene transcription start site and all other variants defined as *trans*-pQTLs. Point size corresponds to −log_10_*P*, capped at 200. The dashed diagonal line indicates equality between variant and gene position, and chromosome boundaries are shown by faint grid lines. The upper track shows the number of associated protein targets per approximately 1 Mb genomic region, with point size indicating the number of independent lead variants and color indicating the dominant pQTL class in that region. Independent lead pQTLs were defined by per-protein LD clumping using index *P* < 5 × 10^-8^ / 4,894, *r*^2^ < 0.001, and a 10 Mb window.

**Figure 3.**
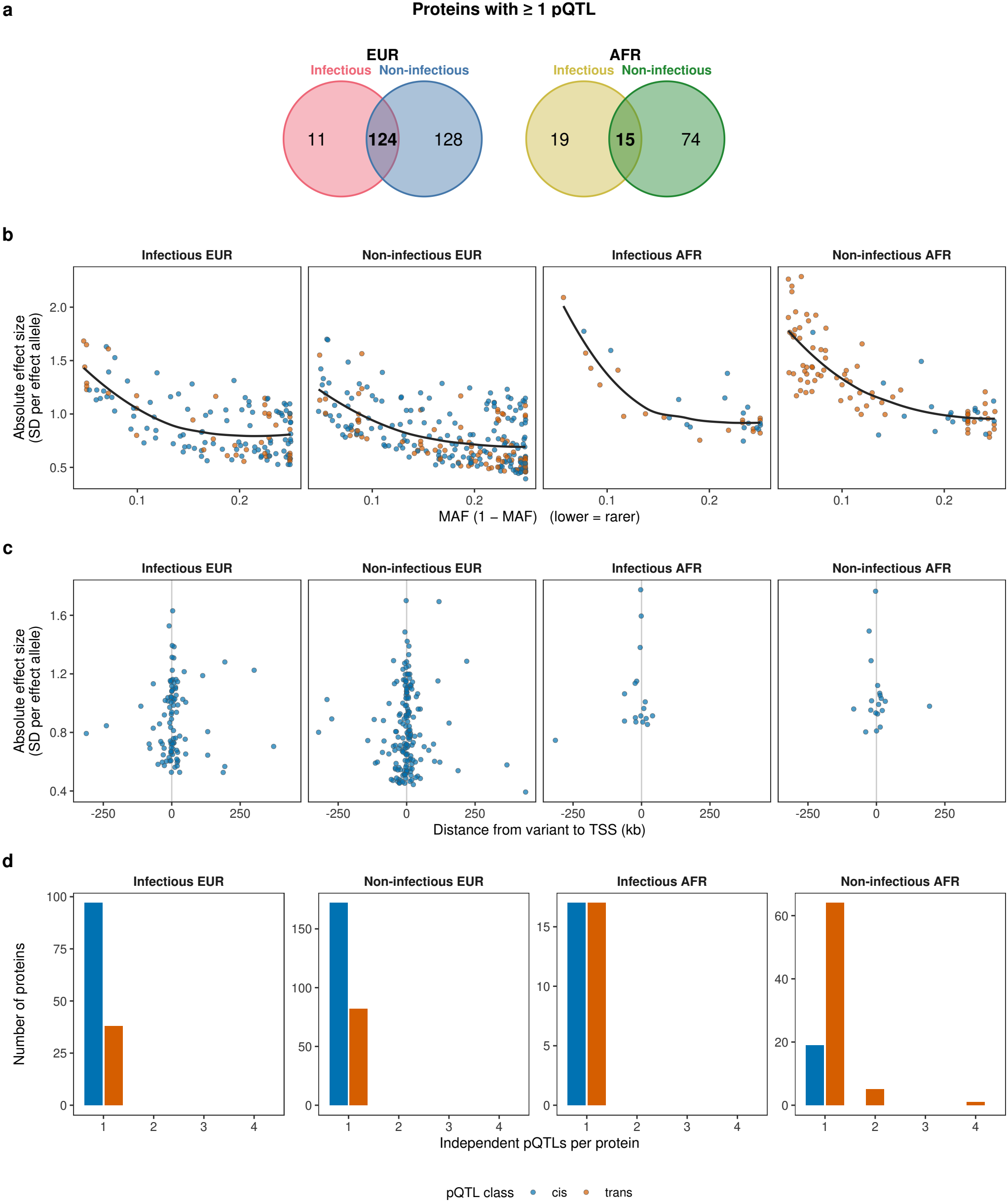
Properties of independent lead pQTLs across infection and ancestry groups. a, Venn diagrams showing overlap in proteins with at least one pQTL between infectious and non-infectious blood draws within EUR and AFR participants. b, Absolute per-allele effect size, in standard deviation units of the within-group rank-based inverse normal transformed protein level, plotted against MAF × (1 − MAF) for *cis*- and *trans*-pQTLs. Lines show loess-smoothed trends. c, Absolute per-allele effect size plotted against distance from the lead variant to the gene transcription start site for *cis*-pQTLs. d, Number of independent pQTLs per protein, stratified by *cis* and *trans* classification. Sample sizes were 264 infectious EUR blood draws, 391 non-infectious EUR blood draws, 83 infectious AFR blood draws, and 72 non-infectious AFR blood draws. EUR, European ancestry; AFR, African ancestry; MAF, minor allele frequency; TSS, transcription start site.

In EUR, at the protein level, 124 of the 135 proteins (91.9%) with a pQTL in infectious samples also had one in non-infectious samples, whereas 128 of the 252 proteins with a pQTL in non-infectious samples did not have one in infectious samples (**Figure 3a**). Lead variant characteristics were consistent with established pQTL architecture, with variants of lower allele frequency tending to have larger effects and lead *cis*-pQTL concentrated near the transcription start site of the corresponding protein-coding gene (**Figure 3b,c**). After LD clumping, we identified 135 independent lead pQTLs for 135 proteins in infectious EUR and 254 lead pQTLs for 252 proteins in non-infectious EUR; 97 of 135 (71.9%) and 172 of 254 (67.7%) were *cis*-pQTLs, respectively (**Figure 4**; **Supplementary Tables 6 and 7**). The larger number of lead pQTLs in non-infectious EUR is consistent with its larger sample size compared with infectious EUR (391 vs 264 blood draws).

**Figure 4.**
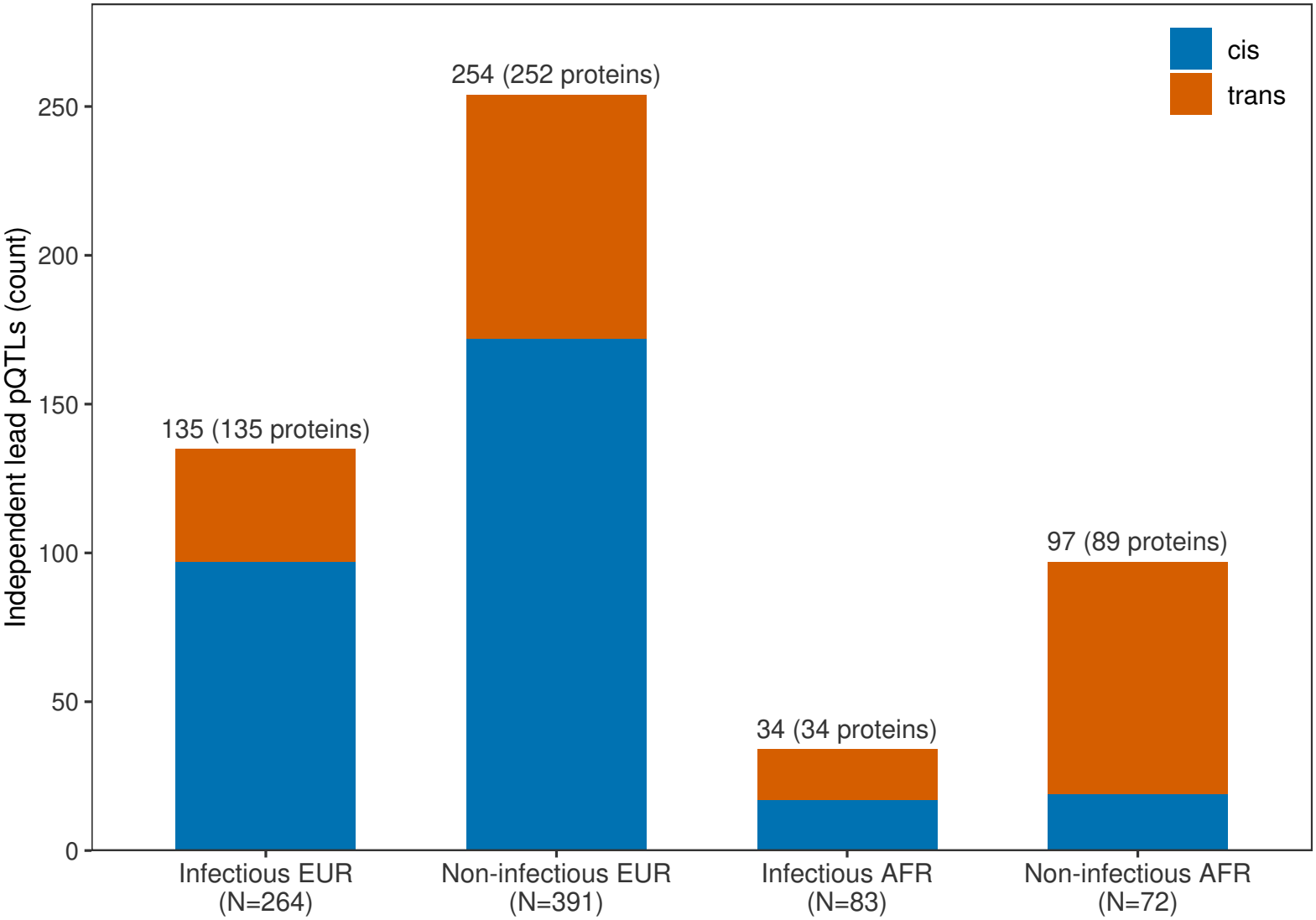
Independent lead pQTL counts by infection status and ancestry. Counts of independent lead pQTLs after per-protein LD clumping are shown for infectious EUR, non-infectious EUR, infectious AFR, and non-infectious AFR analyses. Bars are stratified by *cis* and *trans* classification, with *cis*-pQTLs defined as variants within 1 Mb of the gene transcription start site. Bar labels indicate the total number of independent lead pQTLs and the number of proteins with at least one lead pQTL. LD clumping used index *P* < 5 × 10^-8^ / 4,894, *r*^2^ < 0.001, and a 10 Mb window. Sample sizes are shown on the x-axis.

In AFR, the number of detected lead pQTLs was lower, consistent with the smaller sample sizes. After LD clumping, we identified 34 independent lead pQTLs for 34 proteins in infectious AFR and 97 lead pQTLs for 89 proteins in non-infectious AFR (**Figure 4**; **Supplementary Tables 6 and 7**). Most proteins had a single independent lead pQTL, although the non-infectious AFR analysis included a small number of proteins with multiple independent *trans* signals (**Figure 3d**). The non-infectious AFR analysis also showed a high proportion of *trans* lead pQTLs, with 78 of 97 signals classified as trans (80.4%). This finding should be interpreted cautiously because LD clumping in this group used an in-sample LD reference of only 72 individuals, and shorter LD blocks in African-ancestry populations may reduce the stability of lead variant definition in small samples. Consistent with this interpretation, one signal at chr12:26.1 Mb in the non-infectious AFR analysis was associated in *trans* with nine functionally unrelated protein targets, suggesting a sample- or LD reference-sensitive signal (**Figure 2d**).

### Effect size heterogeneity across infection status, ancestry, and external cohort

To assess whether genetic effects on plasma protein levels differed by infection status, ancestry, or cohort, we compared per-allele effect estimates between pairs of GWAS using Welch tests for effect-size heterogeneity. For each comparison, we retained protein-variant associations that reached Criteria 1 and were available in both datasets, tested heterogeneity for each association, LD clumped heterogeneous variants to define independent lead signals, and then applied Criteria 2, defined as a heterogeneity *P-*value < 0.05 divided by the number of LD clumped variants.

We performed six pairwise heterogeneity analyses (**Supplementary Table 8**). Three comparisons tested infection-related differences within or across cohorts, including infectious EUR versus deCODE, infectious EUR versus non-infectious EUR, and infectious AFR versus non-infectious AFR. One comparison tested ancestry-related differences during infection, comparing infectious EUR with infectious AFR. Two comparisons served as controls in which infection status was not expected to be the primary driver of effect-size differences, including non-infectious EUR versus non-infectious AFR and non-infectious EUR versus deCODE.

Before LD clumping, the number of genome-wide significant heterogeneous variants varied widely across the six pairwise comparisons (**Figure 5a**; **Supplementary Table 8**). After LD clumping, these signals were reduced to a smaller set of independent lead variants (**Figure 5b**; **Supplementary Table 8**). The infectious EUR versus deCODE comparison yielded 90 independent leads for 89 proteins, including 67 *cis* (74.4%) and 23 *trans* (25.6%) leads (**Supplementary Table 9**). The infectious EUR versus non-infectious EUR comparison yielded 185 leads for 96 proteins with 87 *cis* (47.0%) and 98 *trans* (53.0%), while the infectious AFR versus non-infectious AFR comparison yielded 43 leads for 29 proteins with 19 *cis* (44.2%) and 24 *trans* (55.8%). The infectious EUR versus infectious AFR comparison yielded 173 leads for 92 proteins with 84 *cis* (48.6%) and 89 *trans* (51.4%). The two control comparisons yielded 405

**Figure 5.**
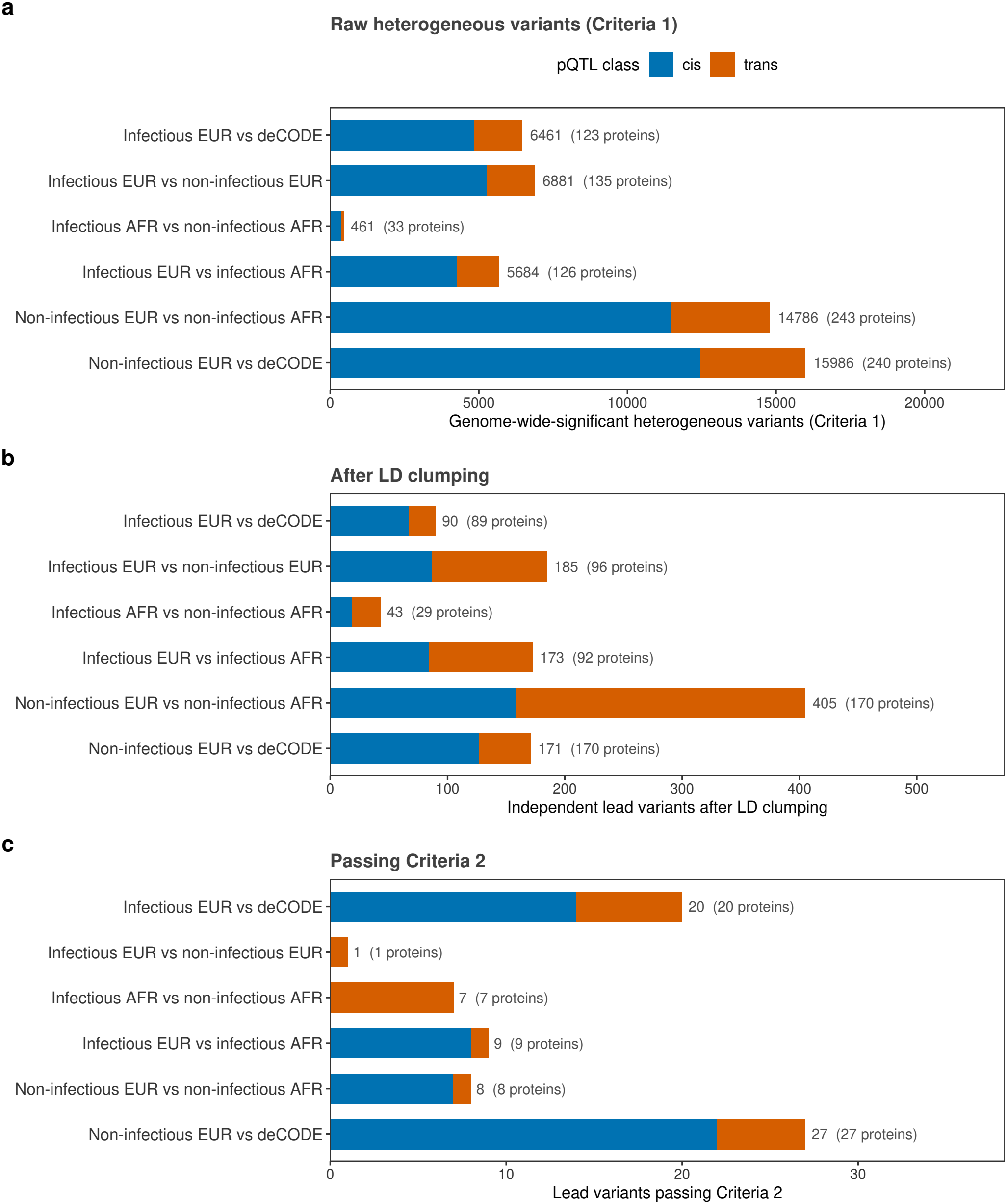
Effect-size heterogeneity across infection status, ancestry, and external cohort comparisons. Counts of heterogeneous protein-variant associations are shown for each of the six pairwise Welch tests at three analysis stages. a, Protein-variant associations reaching Criteria 1, defined as *P* < 5 × 10^-8^ / 4,894 in the discovery GWAS. b, Independent lead signals after LD clumping. c, Independent lead signals passing Criteria 2, defined as heterogeneity *P* < 0.05 divided by the number of LD clumped lead signals. Bars are stratified by *cis* and *trans* classification, and labels indicate the total number of signals and the number of proteins represented.

pQTLs associated with 170 proteins with 159 *cis* (39.3%) and 246 *trans* signals (60.7%) for non-infectious EUR versus non-infectious AFR and 171 leads associated with 170 proteins with 127 *cis* (74.3%) and 44 *trans* (25.7%) for non-infectious EUR versus deCODE. In contrast to the primary pQTL GWAS, the heterogeneity analyses did not show consistent *cis* predominance. For example, only 87 of 185 leads in the infectious EUR versus non-infectious EUR comparison were *cis*, corresponding to 47.0%.

After applying Criteria 2, the number of heterogeneity signals was markedly reduced (**Figure 5c**; **Supplementary Table 8**). The infectious EUR versus deCODE comparison retained 20 lead pQTLs, whereas the matched within-cohort infectious EUR versus non-infectious EUR comparison retained one lead pQTL. The infectious AFR versus non-infectious AFR comparison retained seven leads, and the infectious EUR versus infectious AFR comparison retained nine leads. The two control comparisons retained eight and 27 leads, respectively. The presence of Criteria 2 signals in the control comparisons indicates that effect-size heterogeneity can arise from cohort differences, sampling variation, ancestry-related differences in allele frequency or LD, and other technical or biological sources not specific to infection.

Among the 20 Criteria 2 leads from the infectious EUR versus deCODE comparison, the strongest heterogeneity signals included RARRES1, EBI3, ABO, LCT, VTN, MINOS1, ALDH5A1, TPSB2, CCL15, and GLT8D1 (**Supplementary Table 10**). Effect estimates for these 20 loci across BQC19 and deCODE are shown in **Figure 6**. Because the external cohort comparison with deCODE identified more Criteria 2 signals than the matched within-BQC19 EUR infection comparison, these loci should be interpreted as candidate context-dependent pQTLs.

**Figure 6.**
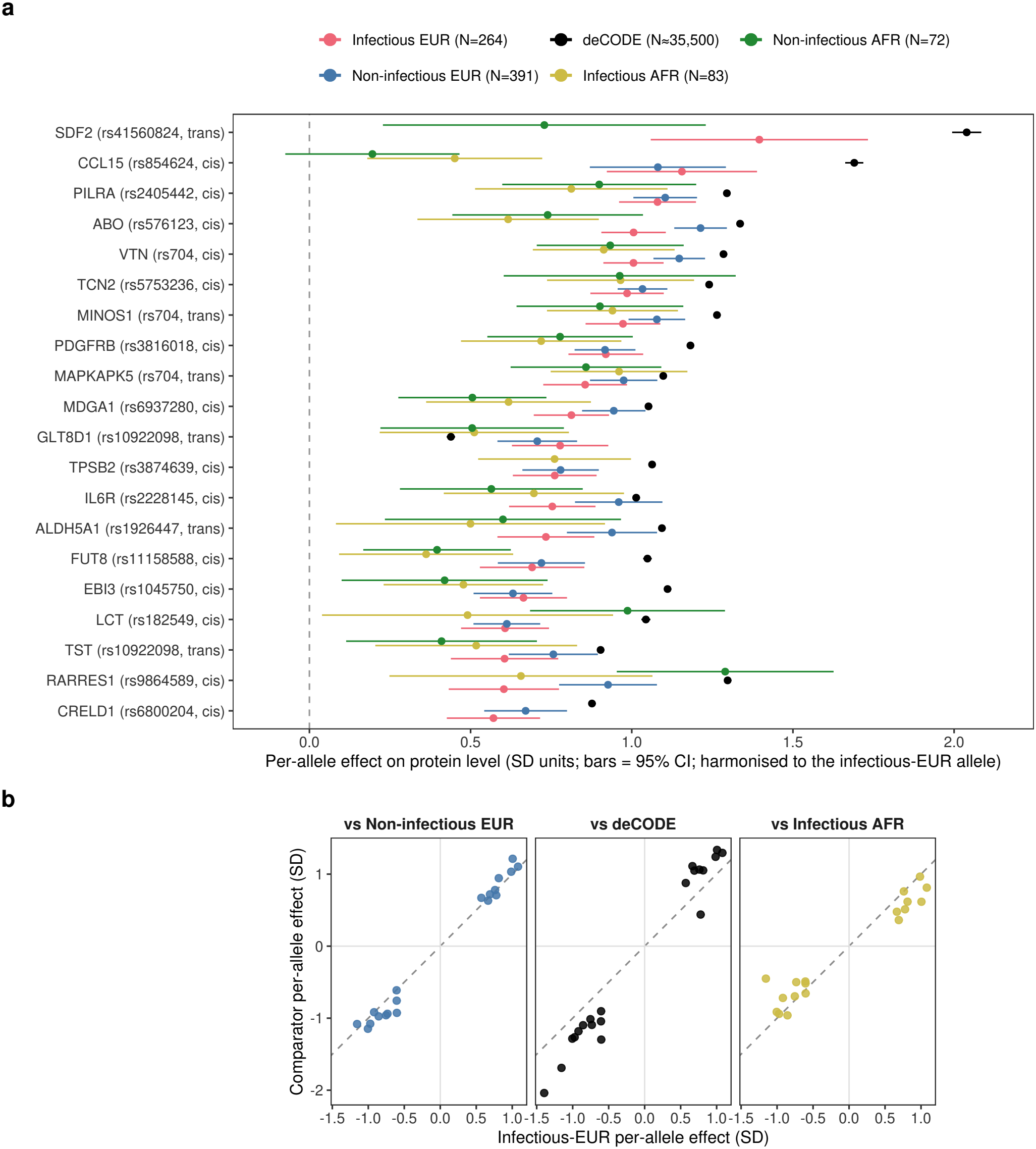
Cross-cohort effect estimates for the 20 infectious EUR versus deCODE lead pQTLs. a, Per-allele effect estimates for each of the 20 lead pQTLs across BQC19 and deCODE analyses. Effect estimates are shown in standard deviation units of the within-group rank-based inverse normal transformed protein level and are harmonized to the infectious EUR effect allele. Points indicate effect estimates and horizontal bars indicate 95% confidence intervals. The dashed vertical line indicates no effect. b, Concordance of infectious EUR effect estimates with comparator estimates. The x-axis shows the infectious EUR effect estimate and the y-axis shows the corresponding effect estimate in each comparator analysis. The dashed diagonal line indicates y = x.

We next evaluated ancestry-related heterogeneity during infection. The infectious EUR versus infectious AFR comparison directly assessed whether pQTL effects during infection differed by genetic ancestry. Of 173 LD-clumped heterogeneous leads, nine passed Criteria 2, representing pQTLs for CCL25, SIRPA, KISS1, BST1, ENPP7, CBLN1, F7, CCL15, and CTRB2 (eight *cis*; **Supplementary Table 11**). The small number of Criteria 2 signals suggests limited evidence for large ancestry-related differences in pQTL effects during infection among the tested loci.

### Colocalization of infectious EUR with deCODE

The 20 leads were selected because the infectious-EUR and deCODE effect sizes differed in heterogeneity testing. Such a difference can arise either because the two cohorts tag different causal variants at the locus, or because they share a single causal variant estimated at different magnitudes. To distinguish these, for each of the 20 leads we performed Bayesian colocalization between the infectious-EUR and deCODE pQTL signals (**Supplementary Figures 2–21**). Nineteen of 20 colocalized (**Supplementary Table 10**). The one that did not colocalize was EBI3 (rs1045750; PP.H4 = 0.028, PP.H3 = 0.97). ABO and IL6R colocalized as expected due to their involvement in infection and served as positive controls. The 19 colocalizing associations corresponded to 19 protein targets at 16 distinct lead variants, reflecting two loci with multiple associated protein targets. The rs704 locus was associated with three proteins, including VTN as a *cis*-pQTL and MAPKAPK5 and MINOS1 as *trans*-pQTLs. The rs10922098 locus was associated with two proteins, GLT8D1 and TST, both of which were *trans*-pQTLs. The remaining 14 lead variants were each associated with a single protein target, comprising 12 *cis*-pQTLs and two *trans*-pQTLs. These multi-target loci may represent pleiotropic pQTL effects or shared regional regulation of circulating protein levels.

### Within-BQC19 validation of infection-dependent pQTL effects

Because the 20 leads were identified through comparison with an external cohort, we next assessed whether they showed evidence of infection-dependent effects within BQC19.

Effect estimates were directionally concordant across datasets (**Figure 6**, **Supplementary Table 10**; *r* = 0.994 between infectious- and non-infectious-EUR for the 19 loci with estimates available in both BQC19 infection strata, and *r* = 0.987 between infectious-EUR and deCODE), consistent with the colocalization results showing that most prioritized loci represented shared pQTL signals rather than distinct causal variants.

We then fitted individual-level SNP × infection interactions within BQC19, pooling infectious and non-infectious EUR draws in a mixed model with a random intercept for the 41 participants sampled in both states (**Methods**). All 20 EUR lead pQTLs were associated with their corresponding protein levels in the pooled model (*P* < 0.05). RARRES1 showed a Bonferroni-significant interaction (*P* = 7.49 × 10^-4^), with its per-allele effect attenuated during infection; in total, three loci showed nominal interaction evidence: RARRES1, ABO, and VTN (**Supplementary Table 12, Figure 7a**). RARRES1 also had the strongest heterogeneity *P* value (*P* = 5.93 × 10^-14^) and colocalized with deCODE (PP.H4 = 0.96).

**Figure 7.**
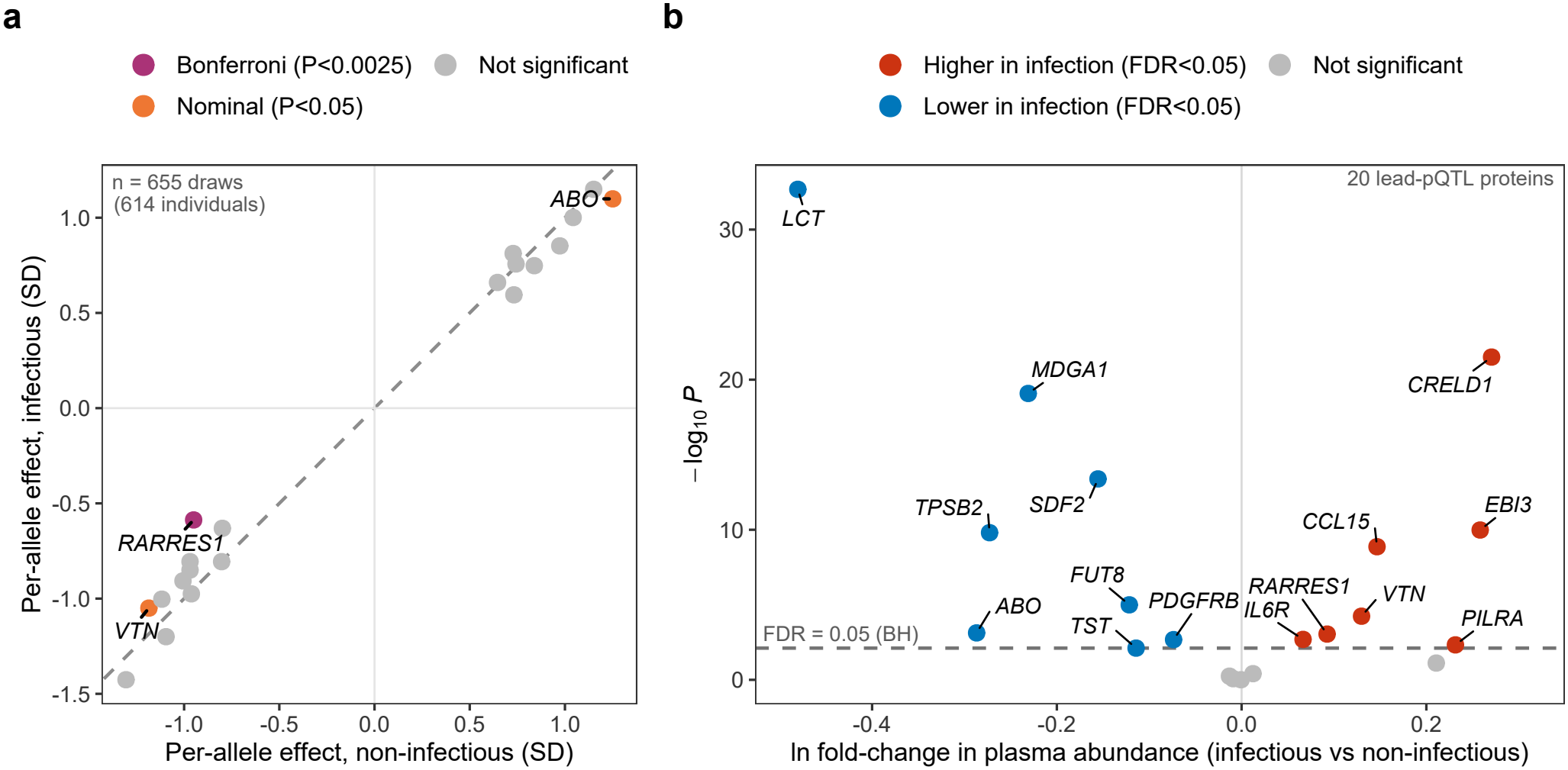
Within-BQC19 infection-related effects among the 20 lead pQTL proteins. a, SNP × infection interaction analysis for the 20 lead pQTLs from the infectious EUR versus deCODE comparison. Per-allele effects in non-infectious EUR blood draws are plotted on the x-axis and per-allele effects in infectious EUR blood draws are plotted on the y-axis, in standard deviation units. The dashed diagonal line indicates equal effects across infection status. Points are colored by interaction significance, with Bonferroni significance defined as *P* < 0.05 / 20 and nominal significance defined as *P* < 0.05. RARRES1, ABO, and VTN are labeled. b, Differential plasma abundance analysis for the 20 lead pQTL proteins. The x-axis shows the natural-log (ln) fold-change comparing infectious with non-infectious blood draws, and the y-axis shows −log_10_*P*. The horizontal dashed line indicates the Benjamini-Hochberg FDR < 0.05 threshold. Proteins significantly higher or lower during infection are labeled.

### Plasma abundance of the lead-pQTL proteins by infection status

We next tested whether the 20 lead pQTL proteins differed in plasma abundance between infectious and non-infectious draws. Fifteen of the 20 differed at FDR < 0.05 (**Supplementary Table 13, Figure 7b**). CRELD1, EBI3, CCL15, VTN, RARRES1, IL6R, and PILRA were higher during infection, whereas LCT, MDGA1, SDF2, TPSB2, FUT8, ABO, PDGFRB, and TST were lower. Several proteins with higher abundance during infection, including EBI3, a subunit of IL-27 and IL-35, and the chemokine CCL15, have immune-related functions. These findings indicate that many prioritized pQTL proteins were infection-responsive at the abundance level, even when the underlying genetic effects were largely stable across infection status.

### Prioritization

We ranked the 20 proteins using a composite score combining heterogeneity strength, deCODE colocalization, *cis* status, abundance change, the within-cohort interaction, druggability, and known immune or COVID-19 relevance (**Supplementary Table 14**). VTN and ABO ranked highest (score 6), followed by PDGFRB, IL6R, and RARRES1 (score 5). Of these, RARRES1 had Bonferroni-significant within-cohort interaction evidence, whereas ABO and VTN showed nominal interaction evidence. Two prioritized proteins had direct approved-drug target evidence, including IL6R, targeted by tocilizumab and sarilumab, and PDGFRB, targeted by imatinib. ALDH5A1 was considered pathway-relevant but was not counted as a direct approved-drug target because vigabatrin acts on GABA transaminase rather than ALDH5A1.

## Discussion

In this study, we characterized the genetic regulation of 4,894 circulating proteins across infection status and genetic ancestry in BQC19. We identified pQTLs in infectious and non-infectious EUR and AFR participants and found that, in EUR, most proteins with a pQTL in infectious draws also had one in non-infectious draws, supporting broad stability of genetic effects on plasma protein levels. Effect size heterogeneity analyses highlighted candidate context-dependent pQTLs, particularly in the infectious EUR versus deCODE comparison, and colocalization showed that most of these signals reflected shared causal pQTLs. Within BQC19, RARRES1 showed the strongest evidence for infection-dependent genetic regulation, whereas ABO and VTN showed nominal interaction evidence. In contrast, 15 of the 20 prioritized lead pQTL proteins differed in abundance by infection status, indicating that acute infection more commonly altered circulating protein levels than the underlying genetic effects. Together, these findings suggest that infection status is associated with broad differences in circulating protein abundance, whereas infection-dependent modulation of pQTL effects is more selective, with RARRES1 emerging as the clearest candidate locus for dynamic genetic regulation during infection.

Plasma proteome pQTL studies have previously mapped genetic effects on circulating proteins across large population cohorts and multiple ancestries^9,20–24^, but fewer studies have directly tested whether these effects differ during acute infection. Our results suggest that cross-cohort heterogeneity can identify candidate context-dependent pQTLs but should not by itself be interpreted as definitive evidence of infection dependence. Instead, the combination of colocalization, high concordance of effect estimates, and within-cohort SNP × infection testing indicates that many loci represent shared pQTLs whose estimated magnitudes differ across datasets, while a smaller subset show evidence of infection-dependent regulation within BQC19. This distinction is important because it separates robust pQTL replication across cohorts from true modulation of genetic effects by infection status. In this study, RARRES1 showed the clearest evidence across the heterogeneity, colocalization, within-cohort interaction, and abundance analyses. *RARRES1*, also known as *TIG1*, encodes retinoic acid receptor responder 1, a type I membrane protein originally identified as a retinoic acid receptor-responsive gene^25^. Although its role in COVID-19 remains unclear, the convergence of genetic and abundance evidence in BQC19 supports follow-up of this locus in larger infected cohorts.

In the infectious EUR versus infectious AFR comparison, we identified nine lead pQTLs with evidence of ancestry-related effect size heterogeneity during infection. The small number of ancestry-differential pQTLs is consistent with how ancestry may shape immune gene regulation. Previously, Randolph et al.^26^ reported that genetic-ancestry effects on the response to influenza A are pervasive but largely cell-type specific and traceable to cis-regulatory variation; because plasma integrates proteins across many cell types, such cell-type-specific effects may be attenuated in a circulating-proteome readout. Distinguishing genuine ancestry-dependent regulation of the proteome during infection from the lower power of the AFR analysis will require substantially larger infected AFR cohorts.

Our study also has several strengths. First, we performed proteome-wide pQTL mapping across infectious and non-infectious blood draws in both EUR and AFR participants, allowing us to compare genetic effects by infection status and ancestry within the same study. Second, we used pairwise effect size heterogeneity testing to identify candidate context-dependent pQTLs, followed by LD clumping and a stricter significance threshold to prioritize independent signals. The use of Welch tests was appropriate for direct comparisons involving few cohorts and avoids relying on Cochran’s Q in settings where asymptotic assumptions may be less stable. Third, we integrated multiple complementary analyses to interpret the externally identified heterogeneity signals. By combining colocalization, within-BQC19 SNP × infection interaction testing, and infection-associated abundance analyses, we distinguished shared pQTL signals from candidate infection-dependent regulation and identified proteins whose circulating levels change during infection. Finally, repeated blood draws in a subset of participants allowed us to model within-person correlation and provided additional support for the within-cohort validation analyses.

Our study has several limitations. First, sample sizes were modest, particularly for AFR participants, limiting power to detect trans-pQTLs, ancestry-related heterogeneity, and SNP × infection interactions. These findings therefore require replication in larger and more diverse infected cohorts. Second, the infectious EUR versus deCODE comparison may reflect cohort differences in sample size, health status, processing, or standardized effect scale, so we used within-BQC19 SNP × infection testing as a complementary validation analysis. Third, infection status was inferred from blood-draw timing relative to testing and symptom onset, and residual misclassification or selection bias may remain. For example, individuals contributing non-infectious draws may differ clinically from those contributing infectious draws, although repeated measures from the same individuals were modelled with random intercepts. Finally, SomaScan measures only part of the circulating proteome, and aptamer-based assays may not capture all isoforms, post-translational modifications, or cell-type-specific regulatory effects. Larger longitudinal proteomic studies will be needed to confirm candidate dynamic pQTLs during infection.

In conclusion, our study provides evidence that the genetic architecture of the circulating proteome is mostly stable across infection status, but that selected loci may show context-dependent regulation during infection. By integrating pQTL mapping across ancestry and infection strata with heterogeneity testing, colocalization, within-cohort validation, and abundance analyses, we identified candidate dynamic pQTLs and infection-responsive proteins. These findings advance the study of how host genetic variation influences protein biology in acute infection and may help prioritize molecular pathways relevant to infectious and immune-mediated disease.

## Methods

### Study participants

The Biobanque Québécoise de la COVID-19 (BQC19) is a biobank in Québec, Canada which was initiated to enable quick data-sharing in a global effort to mitigate the impact of the COVID-19 crisis (see https://www.quebeccovidbiobank.ca/ for more information)^27^. The BQC19 includes clinical, phenotypic, transcriptomic, immune-serology, and metabolomic data. Patients in the BQC19 were recruited from across the province of Québec with blood samples collected from participants with COVID-19 presenting severe and non-severe symptoms as well as control samples collected from patients without COVID-19. As of May 23, 2022, blood samples had been collected from 4,657 consenting participants across 10 different clinical sites in Québec, amounting to 32,588 biological samples.

For our study, we used BQC19 blood samples from 747 unique individuals for a total of 810 samples with available proteomic data from the SomaLogic SomaScan® assay. These patients were recruited from the Jewish General Hospital (JGH) and Centre Hospitalier de l’Université de Montréal (CHUM) in Montréal, Québec, Canada, both of which are university affiliated hospitals. Demographic and clinical characteristics of the individuals providing blood samples for this study are presented in **Table 1**. Trained clinicians and trained research coordinators performed medical chart reviews and patient interviews to collect the demographic and clinical data.

Samples were grouped into infectious blood draws or non-infectious blood draws (defined in later section of the methods) and further categorized by EUR or AFR ancestry (**Table 1**). The average age of EUR individuals was 63.8 years (s.d. = 19.3 years) and 50.8% were women. The average age of AFR individuals was 49.2 years (s.d. = 17.8 years) and 47.4% were women. Other characteristics including batch (samples were sent to SomaLogic for proteomic profiling at two different time periods), body mass index (BMI), and comorbidities such as diabetes, chronic obstructive pulmonary disease (COPD), chronic kidney disease, congestive heart failure, hypertension, liver disease, and smoking status are also presented in **Table 1**.

### Plasma sample preparation

Blood samples from the BQC19 were collected using acid citrate dextrose (ACD) tubes and all plasma samples sent to SomaLogic for proteomic profiling were measured with the SomaScan version 4 assay. The SomaScan proteomic platform contains 5,284 Slow Off-Rate Modified Aptamers (SOMAmer reagents) which bind to plasma samples and provide quantitative measurements of protein levels in the form of relative fluorescence units (RFUs). These aptamers are modified to bind to specific proteins and later quantified on DNA microarrays. SomaLogic performs quality control including normalization and calibration steps to remove systematic biases due to raw assays or samples. More details on SomaLogic normalization can be found in their Technical Note (https://www.mcgill.ca/genepi/files/genepi/bqc19_jgh_prt_tech_note_0.pdf)^28^, but in brief, the normalization procedure involves three steps: hybridization control normalization, intraplate median signal normalization, and plate scaling and calibration which are performed in a non-consecutive fashion.

### Infectious and non-infectious definitions

We labeled blood draws as infectious or non-infectious following the detailed flowchart in **Supplementary Figure 1**. For all individuals providing plasma samples in this study, we collected COVID-19 test results, COVID-19 status, the date of symptom onset (DOS), and the blood draw date. With this information, we defined blood draws as infectious or non-infectious if they satisfied all the following criteria:

Infectious blood draws:

1. Individual has tested positive for COVID-19
2. Individual has tested positive for COVID-19 with a COVID-19 test date between DOS -7 days (inclusive) and DOS + 14 days (inclusive).

Among blood draws taken between DOS – 7 days (inclusive) and DOS + 14 days (inclusive), the blood draw date closest to the DOS was labeled the “infectious” blood draw for that individual.

Non-infectious blood draws:

1. Individual has never tested positive for COVID-19
2. Individual has tested positive for COVID-19 with a COVID-19 test date between DOS –

7 days (inclusive) and DOS + 14 days (inclusive) and

a. has had a blood draw date between DOS + 31 days (inclusive) and DOS + 90 days (inclusive). The latest blood draw date is labeled the “non-infectious” blood draw for that individual.

or

b. has had a blood draw date earlier and up to DOS – 15 days (inclusive). The earliest blood draw date is labeled the “non-infectious” blood draw for that individual.

or

c. has had a blood draw date any time later than DOS + 91 days (inclusive). The earliest blood draw date is labeled the “non-infectious” blood draw for that individual.

3) Individual has tested positive for COVID-19 with a COVID-19 test date either earlier than DOS – 7 days or greater than DOS + 14 days and

a. has had a blood draw date earlier and up to 15 days before the first positive COVID-19 test date (inclusive). The earliest blood draw date is labeled the “non-infectious” blood draw for that individual.

or

b. has had a blood draw date between 31 days after the first positive COVID-19 test date (inclusive) and up to 90 days after the first positive COVID-19 test date (inclusive). The latest blood draw date is labeled the “non-infectious” blood draw for that individual.

or

c. has had a blood draw date later than 91 days after the first positive COVID-19 test date (inclusive). The earliest blood draw date is labeled the “non-infectious” blood draw for that individual.

### Protein measurements

Blood samples were sent to SomaLogic at two different time periods during the COVID-19 pandemic providing two batches of proteomic measurements. To adjust for possible batch effects, we performed a parametric adjustment using the ComBat function implemented in the sva package^29^, which uses an empirical Bayesian framework to perform batch effect removal^30^. The batch correction was performed for infectious and non-infectious samples separately instead of altogether to prevent the introduction of biological artifacts. Protein levels from infectious draws were natural log transformed before this adjustment, whereas levels from non-infectious draws were adjusted on the relative fluorescence unit scale without log transformation. Three samples were assayed in both batches, and we kept the batch 1 measurement for these.

For pQTL analysis, we included 4,894 aptamers after removal of SOMAmer reagents that represented non-human proteins or controls (NoneX, NonHuman, Spuriomer, HybControlElution, NonBiotin, NonCleavable), aptamers that were deprecated by SomaLogic, and aptamers that mapped to more than one gene. The deCODE proteomics study^20^ used 4,907 aptamers targeting 4,719 unique proteins, but we removed 13 aptamers from this list due to their targets being pseudogenes, long non-coding RNAs, immunoglobulin genes, or due to the absence of an Ensembl ID (**Supplementary Table 3**).

### Genotyping and imputation

The Axiom Precision Medicine Research Array (PMRA) Kit was used to genotype samples. For individuals with protein measurements, we removed the ones that were genotyped twice if imputation was of low quality during the imputation process. For imputed data, we used the Trans-Omics for Precision Medicine (TOPMed) Imputation Reference panel which is a recently released diverse reference panel that contains 97,256 human genomes and 308,107,085 genetic variants. The TOPMed imputed data were stored in binary GEN (BGEN) file format and were converted to plink files (bim, bed, and fam) for all 22 autosomes. We used PLINK2^31^ (https://www.cog-genomics.org/plink/2.0/) to trim the imputed data during the conversion to plink files to reduce unnecessary memory usage and compute time during genome-wide association (GWA) analyses. The trimming process was as follows: only using SomaLogic samples (2665 samples) instead of all imputed samples (--keep flag), retaining only SNPs with minor allele frequency (MAF) > 0.01 to remove many rare variants, removing all variants with more than 10% missing rate (i.e., poorly called variants), and finally removing all variants below a certain information metric (INFO) score within the TOPMed imputation. The INFO score is derived from IMPUTE2^32^ which reports a value between 0 and 1 with a score near 1 indicating with high certainty that a SNP has been imputed correctly. In this study, we considered a SNP with an INFO score > 0.6 as a reliably imputed variant and thus dropped all SNPs with INFO metric < 0.6, consistent with that used by previous large-scale GWA meta-analyses^1^.

### Genome-wide association analyses

For each of the 4,894 tested aptamers, we performed proteomic genome-wide association (GWA) analyses on samples of EUR and AFR ancestry to investigate the dynamic changes of protein quantitative trait loci (pQTLs) between the infectious and non-infectious state. GWA analyses were performed using fastGWA^33^ from the GCTA package^34^ after rank-based inverse normal transformation of protein levels, applied separately to infectious and non-infectious draws before stratifying by ancestry, and adjusting for the first ten principal components, batch, and sex as well as restricting genetic variants to those with MAF > 0.05. The sparse genetic relationship matrix (GRM) required for linear mixed model association testing in fastGWA was generated from SNP data. We first created a full dense GRM using raw genotype SNP data (i.e., non-imputed genotype data) then created a sparse GRM at a cutoff value of 0.05 (--make-bk-sparse 0.05). The significance threshold was set at *P* < 5 x 10^-8^ / 4894 by Bonferroni correction to control for multiple testing. To define independent lead pQTLs, genome-wide significant variants for each protein were LD clumped using in-sample genotypes as the LD reference, separately within each ancestry and infection-status group. LD clumping was performed using PLINK2 with a clumping significance threshold of *P* < 5 x 10^-8^ / 4894, a 10 Mb clumping window, and an *r*^2^ threshold of 0.001. Lead pQTLs were classified as *cis* or *trans* using the 1 Mb transcription start site rule described below.

### Candidate gene annotation

We defined a pQTL association as *cis* if the associated variant was within 1 Mb of the transcription start site of the gene encoding for the protein used as the outcome in the protein GWAS. All other variants that were not *cis* were considered as *trans*. This definition is consistent with previous protein GWAS^20^. The complete list of protein-coding genes targeted by the SomaScan aptamers, and the annotated transcription start site (TSS) regions are listed in **Supplementary Table 3**.

The human protein-coding genes file was generated from Ensembl BioMart^35^ using the version Ensembl 105: Dec 2021 (GRCh38.p13) downloaded from http://uswest.ensembl.org/biomart/martview/e5b712665154b23c9cc170f1f7565754. In the filters section under “GENE”, we filtered the “Gene type” parameter for “protein_coding” genes only and selected “Ensembl Canonical” only. The attributes selected were as follows: Gene name, Gene stable ID, NCBI gene (formerly Entrezgene) ID, HGNC ID, Chromosome/scaffold name, Transcription start site (TSS), Gene start (bp), Gene end (bp). We filtered the Chromosome/scaffold name to only include autosomal (1-22) and sex chromosomes (X and Y) and thus removed alternative chromosomes.

We used Ensembl BioMart to define the TSS for each protein-coding gene by matching on Gene name, Ensembl Gene ID, HGNC ID, Entrez Gene ID. There were 22 genes (out of 4907 genes) which did not match due to various reasons (e.g., being located on an alternative chromosome or being a pseudogene and not a protein coding gene). For these genes, we manually annotated the transcript start site, gene start, and gene end. If the gene contained multiple entries (e.g., KIR2DS2 gene in **Supplementary Table 4**), the transcription start site, gene start, and gene end were annotated as the average of all entries rounded to the nearest base pair. Of these 22 genes, we removed 13 genes because they were pseudogenes, long non-coding RNAs, or immunoglobulin genes, or had no Ensembl ID. The Ensembl BioMart file used to annotate gene TSSs can be found in **Supplementary Table 5**.

### Heterogeneity Testing

To determine whether genetic effects on circulating protein levels differed by infection status, ancestry, or external cohort, we performed heterogeneity testing using Welch’s *t*-test^36^ between effect sizes from GWA analyses. The Welch’s *t*-test is defined as follows:

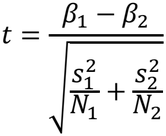

where *β*_1_ is the effect size, *s*_1_ is the standard deviation, *N*_1_ is the sample size, and 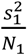 is the square of the standard error 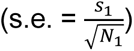 of the first GWAS, respectively. Similarly, *β*_2_ is the effect size, *s*_2_ is the standard deviation, *N*_2_ is the sample size, and 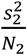 is the square of the standard error of the second GWAS, respectively.

Welch’s *t*-test is a general form of Student’s *t*-test but does not assume equal variances between the two groups being compared. We used Welch’s *t*-test rather than Cochran’s Q because our analyses involved pairwise comparisons between two GWAS effect estimates rather than meta-analysis across many cohorts. Cochran’s Q is commonly used to assess heterogeneity in GWAS meta-analyses^37^, including analyses of effect-size heterogeneity between strata such as sex-specific GWAS of bone mineral density^38^. However, Cochran’s Q may be overly conservative when the number of studies is small^39^, and its chi-square approximation relies on large-sample assumptions that may be less reliable in small-cohort comparisons^40^. Welch’s t-test therefore provided a direct test of pairwise effect-size differences while allowing unequal variances between the two GWAS being compared.

Using GWAS results from infectious EUR, non-infectious EUR, infectious AFR, non-infectious AFR, and deCODE, we performed six pairwise heterogeneity tests. Three comparisons assessed infection-related differences in genetic effects on circulating protein levels: 1) infectious EUR versus deCODE, 2) infectious EUR versus non-infectious EUR, and 3) infectious AFR versus non-infectious AFR. One comparison assessed ancestry-related differences during infection: 4) infectious EUR versus infectious AFR. Two comparisons served as controls: 5) non-infectious EUR versus non-infectious AFR and 6) non-infectious EUR versus deCODE.

For analysis 1 to 4, we retained genome-wide significant genetic variants (*P* < 5 x 10^-8^ / 4894) in the infectious state. For analyses 5 and 6, the same genome-wide significance threshold was used to retain variants from the non-infectious EUR GWAS. Next, to define lead SNPs, we performed linkage disequilibrium (LD) clumping using PLINK2 with a clumping significance level for index variants of 5 x 10^-8^ / 4894, clumping window of 10 Mb, and clumping *r*^2^ threshold of 0.001. Finally, we retained genetic variants with a heterogeneity *P* < 0.05 / number of lead SNPs from LD clumping and performed colocalization analyses on these SNPs.

## Colocalization analyses

To determine whether a single causal variant is responsible for both infectious EUR GWAS and deCODE GWAS signals at a locus, we performed colocalization^41^ using the coloc v5.1.0 package in R (https://chr1swallace.github.io/coloc/). For colocalization between infectious EUR and deCODE, we analyzed the region extending 1 Mb on either side of each lead pQTL that passed the heterogeneity *P-*value threshold after LD clumping. For all colocalization analyses, we used default parameters from the coloc.abf() function: p1 = 10^-4^, p2 = 10^-4^, and p12 = 10^-5^ where p1 is the prior probability that a SNP has a genetic association in the region with trait 1, p2 is the prior probability that a SNP has a genetic association in the region with trait 2, and p12 is the prior probability that a SNP has a genetic association in the region with both trait 1 and trait 2. We defined strong support for hypothesis 4 (H4), that two traits share a single causal variant, as a posterior probability of hypothesis 4 (PP.H4) > 0.8.

## Within-BQC19 SNP × infection interaction analyses

To evaluate whether externally identified heterogeneity signals showed evidence of infection-dependent genetic effects within BQC19, we tested SNP × infection interactions for the 20 lead pQTLs from the infectious EUR versus deCODE comparison. For each lead pQTL, we pooled infectious and non-infectious EUR blood draws and fitted a linear mixed model with within-group rank-based inverse normal transformed protein levels as the outcome. The model included allelic dosage of the lead variant, infection status, the SNP × infection interaction term, age, sex, batch, and the first ten genetic principal components as fixed effects, with a random intercept for individual to account for repeated blood draws. The SNP × infection interaction term tested whether the per-allele effect differed by infection status. *P* values for interaction terms were obtained using Wald tests.

## Differential protein abundance analyses

To test whether lead pQTL proteins differed in abundance by infection status, we analyzed the 20 proteins prioritized from the infectious EUR versus deCODE comparison, pooling infectious and non-infectious draws across EUR and AFR participants (N = 810 draws). For each protein, we fitted a linear mixed model using ln-transformed raw RFU values on the common SomaScan scale as the outcome. The model included infection status, age, sex, batch, ancestry, and the first ten genetic principal components as fixed effects, with a random intercept for individual to account for repeated blood draws. False discovery rate correction was performed across the 20 proteins using the Benjamini-Hochberg procedure.

## Protein prioritization

To prioritize the 20 lead pQTL proteins from the infectious EUR versus deCODE comparison, we ranked them with a composite score that awarded one point for each of seven equally weighted criteria: (i) heterogeneity strength (cross-cohort heterogeneity *P* < 1×10^-6^); (ii) colocalization with deCODE (PP.H4 > 0.8); (iii) *cis*-acting lead variant (within 1 Mb of the gene transcription start site); (iv) infection-associated abundance change (Benjamini-Hochberg FDR < 0.05 in the differential abundance analysis); (v) nominal within-BQC19 SNP × infection interaction (interaction *P* < 0.05); (vi) druggability (an approved drug or clinically tractable target in Open Targets); and (vii) known immune or COVID-19 relevance, assigned from curated domain knowledge to established COVID-19 loci (ABO, IL6R) and to proteins with immune functions (ABO, IL6R, EBI3, CCL15, VTN, PDGFRB, FUT8, TPSB2, PILRA, MAPKAPK5). The seven points were summed into a priority score ranging from 0 to 7, and proteins were ranked by score, with ties broken by deCODE PP.H4.

## Author Contributions

C.-Y.S. conceived and designed the study, performed the analyses, interpreted the results, drafted and revised the manuscript, and approved the final version.

## Competing Interests

C.-Y.S. declares no competing interests related to this work.

## Acknowledgements

C.-Y.S. is supported by a Postdoctoral Research Scholarship (https://doi.org/10.69777/2005819) from the Fonds de recherche du Québec. This work was made possible through open sharing of data and samples from the Biobanque Québécoise de la COVID-19, funded by the Fonds de recherche du Québec -Santé, Génome Québec, the Public Health Agency of Canada and, as of March 2022, the ministère de la Santé et des Services sociaux. We thank all participants to BQC19 for their contribution (https://www.quebeccovidbiobank.ca).

## Use of artificial intelligence

Claude (Anthropic) was used during this work to assist with improvements to grammar, clarity and wording.

## Ethics declarations

All contributing cohorts to the present analyses received ethics approval from their respective research ethics review boards. The Biobanque Québécoise de la COVID-19 (BQC19) received ethical approval from the institutional review boards (IRBs) of the Jewish General Hospital and the Centre hospitalier de l’Université de Montréal (CHUM). All patients enrolled in the BQC19 provided informed consent and the CHUM institutional ethics review board [#MP-02-2020-8929, 19.389] approved the BQC19 project.

## Data availability

The BQC19 is an Open Science Biobank. Instructions on how to access data for individuals from the BQC19 at the Jewish General Hospital site is available at https://www.mcgill.ca/genepi/mcg-covid-19-biobank. Instructions on how to access data from other sites of the BQC19 is available at https://www.bqc19.ca/en/access-data-samples. deCODE GWAS summary statistics for 4,907 aptamers are available at https://www.decode.com/summarydata/.

## Supplementary Figure Legends

**Supplementary Figure 1.** Decision tree for classifying each blood draw as infectious, non-infectious, or unusable from COVID-19 test results, status, date of symptom onset (DOS), and draw dates. Diamonds are decisions; outcome boxes are colored green = non-infectious, blue = infectious + non-infectious, grey = unusable. The exact draw-date windows are in **Methods**.

**Supplementary Figures 2–21**. Colocalization of each of the 20 lead pQTLs (infectious-EUR pQTL versus deCODE). Each figure shows one lead pQTL across the ±1 Mb region around the lead variant: (left) a SNP-by-SNP comparison of -log_10_*P* between the infectious-EUR pQTL (x) and deCODE (y); (right) the two regional association plots against chromosomal position, infectious-EUR (top) and deCODE (bottom). Points are colored by LD *r*^2^ to the lead SNP (binned as in the legend; BQC19 European ancestry reference, n = 614), and the lead SNP is drawn as a purple diamond and labeled. Each title gives the protein. The lead variant and the posterior probability of one shared causal variant (PP.H4; PP.H4 > 0.8 = colocalization) are listed below. deCODE -log_10_*P* is capped at 300. Figures are ordered by genomic position:

**Supplementary Figure 2.** I*L*6R (rs2228145, chr1:154454494, *cis*); PP.H4 = 0.987 (colocalizes).

**Supplementary Figure 3.** *GLT8D1* (rs10922098, chr1:196695521, *trans*); PP.H4 = 0.953 (colocalizes).

**Supplementary Figure 4.** T*S*T (rs10922098, chr1:196695521, *trans*); PP.H4 = 0.964 (colocalizes).

**Supplementary Figure 5.** L*C*T (rs182549, chr2:135859184, *cis*); PP.H4 = 0.992 (colocalizes).

**Supplementary Figure 6.** *CRELD1* (rs6800204, chr3:9953720, *cis*); PP.H4 = 0.979 (colocalizes).

**Supplementary Figure 7.** *RARRES1* (rs9864589, chr3:158712917, *cis*); PP.H4 = 0.958 (colocalizes).

**Supplementary Figure 8.** P*D*GFRB (rs3816018, chr5:150128912, *cis*); PP.H4 = 0.999 (colocalizes).

**Supplementary Figure 9.** S*D*F2 (rs41560824, chr6:31411266, *trans*); PP.H4 = 0.966 (colocalizes).

**Supplementary Figure 10.** M*D*GA1 (rs6937280, chr6:37704146, *cis*); PP.H4 = 0.993 (colocalizes).

**Supplementary Figure 11.** P*I*LRA (rs2405442, chr7:100373690, *cis*); PP.H4 = 0.999 (colocalizes).

**Supplementary Figure 12.** A*B*O (rs576123, chr9:133268896, *cis*); PP.H4 = 0.999 (colocalizes).

**Supplementary Figure 13.** *ALDH5A1* (rs1926447, chr13:46055809, *trans*); PP.H4 = 0.998 (colocalizes).

**Supplementary Figure 14.** F*U*T8 (rs11158588, chr14:65333158, *cis*); PP.H4 = 0.993 (colocalizes).

**Supplementary Figure 15.** T*P*SB2 (rs3874639, chr16:1244821, *cis*); PP.H4 = 0.995 (colocalizes).

**Supplementary Figure 16.** M*A*PKAPK5 (rs704, chr17:28367840, *trans*); PP.H4 = 1.000 (colocalizes).

**Supplementary Figure 17.** M*I*NOS1 (rs704, chr17:28367840, *trans*); PP.H4 = 1.000 (colocalizes).

**Supplementary Figure 18.** V*T*N (rs704, chr17:28367840, *cis*); PP.H4 = 1.000 (colocalizes).

**Supplementary Figure 19.** *CCL15* (rs854624, chr17:36000884, *cis*); PP.H4 = 0.997 (colocalizes).

**Supplementary Figure 20.** E*B*I3 (rs1045750, chr19:4251072, *cis*); PP.H4 = 0.028 (does not colocalize).

**Supplementary Figure 21.** T*C*N2 (rs5753236, chr22:30613833, *cis*); PP.H4 = 0.997 (colocalizes).

## Notes

### Competing Interest Statement

The authors have declared no competing interest.

### Author Declarations

The Institutional Review Board of the Jewish General Hospital, Montréal, Québec, Canada, and the institutional ethics review board of the Centre hospitalier de l'Université de Montréal, Montréal, Québec, Canada (#MP-02-2020-8929, 19.389) gave ethical approval for the Biobanque québécoise de la COVID-19 (BQC19), which provided the data and samples for this work. All participants enrolled in BQC19 provided informed consent.

