## Supplementary Figures 1-21 for "Genetic regulation of the plasma proteome is largely stable during acute COVID-19"

**Supplementary Figure 1. Algorithm for classifying BQC19 blood draws as infectious or non-infectious.**

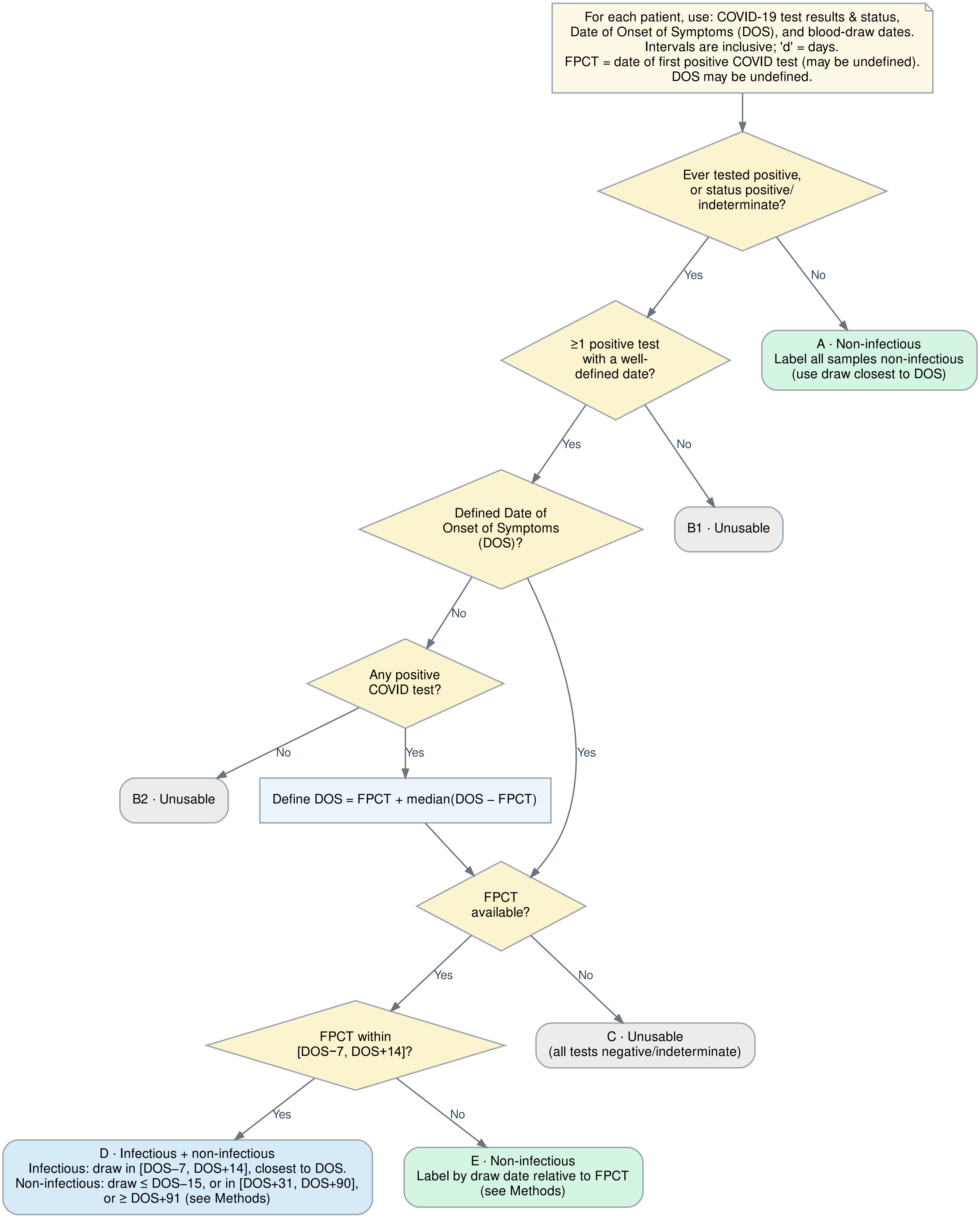

### Supplementary Figure 2. Colocalization of IL6R pQTL between infectious EUR and deCODE.

**IL6R — rs2228145 (chr1:154,454,494) · PP.H4 = 0.987**

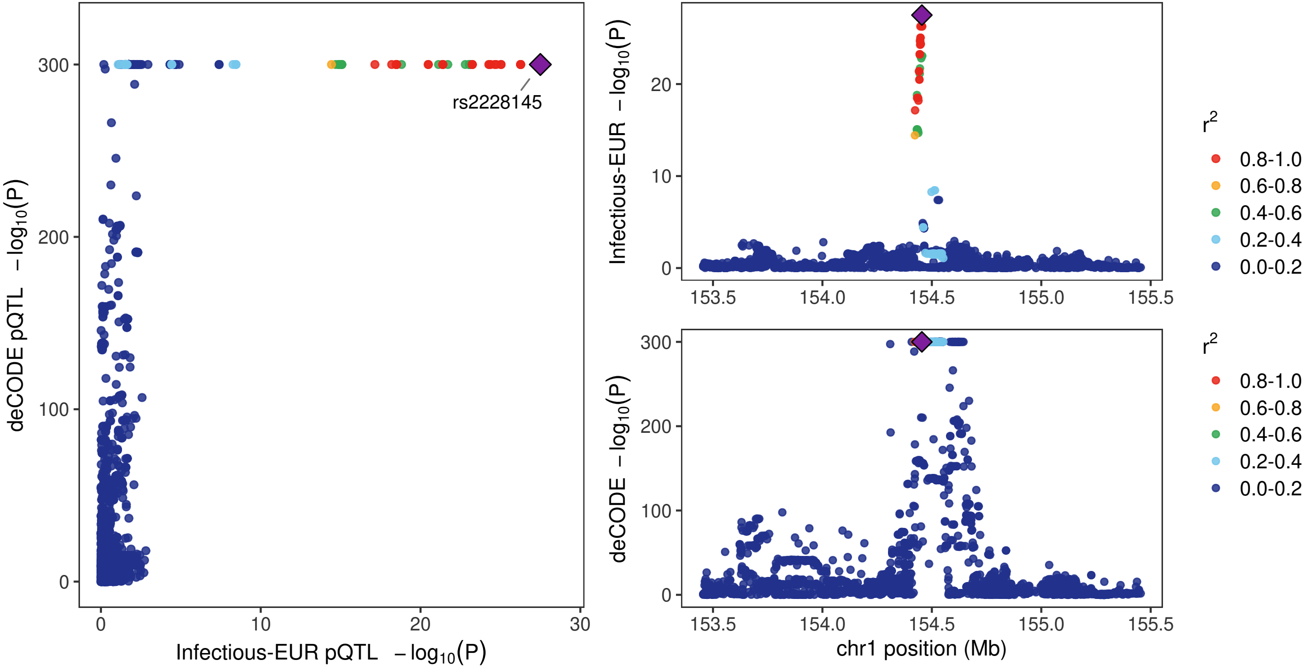

### Supplementary Figure 3. Colocalization of GLT8D1 pQTL between infectious EUR and deCODE.

**GLT8D1 — rs10922098 (chr1:196,695,521) · PP.H4 = 0.953**

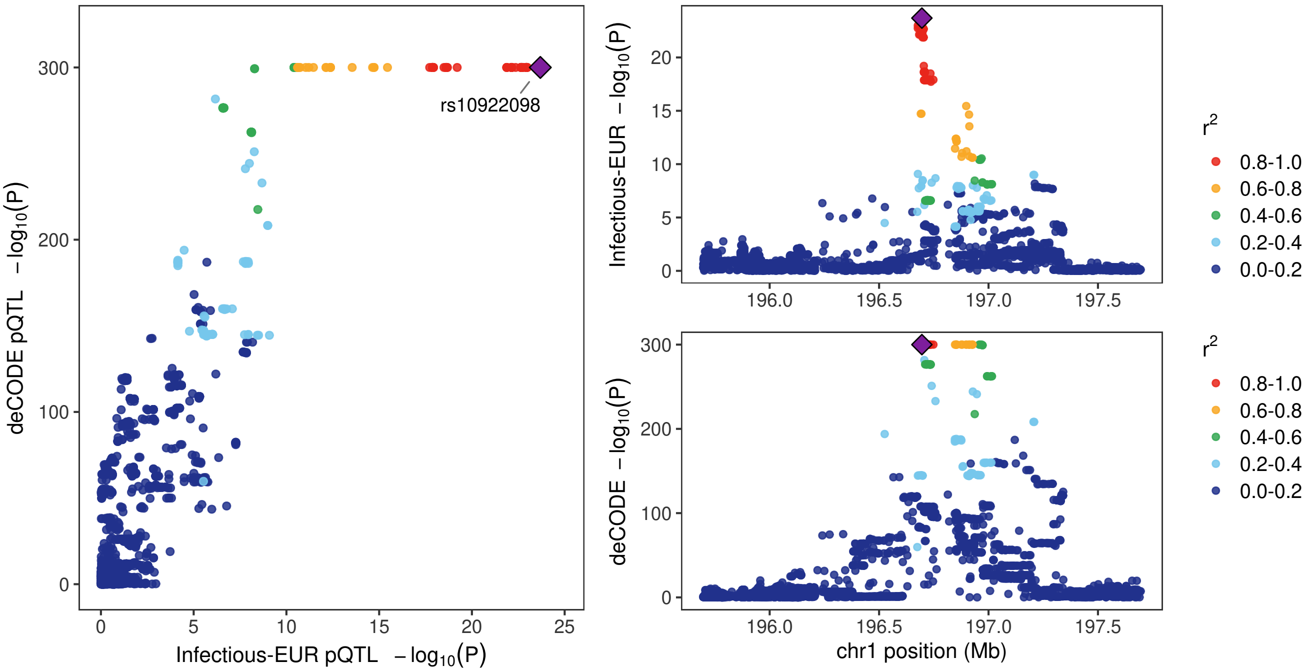

### Supplementary Figure 4. Colocalization of TST pQTL between infectious EUR and deCODE.

**TST — rs10922098 (chr1:196,695,521) · PP.H4 = 0.964**

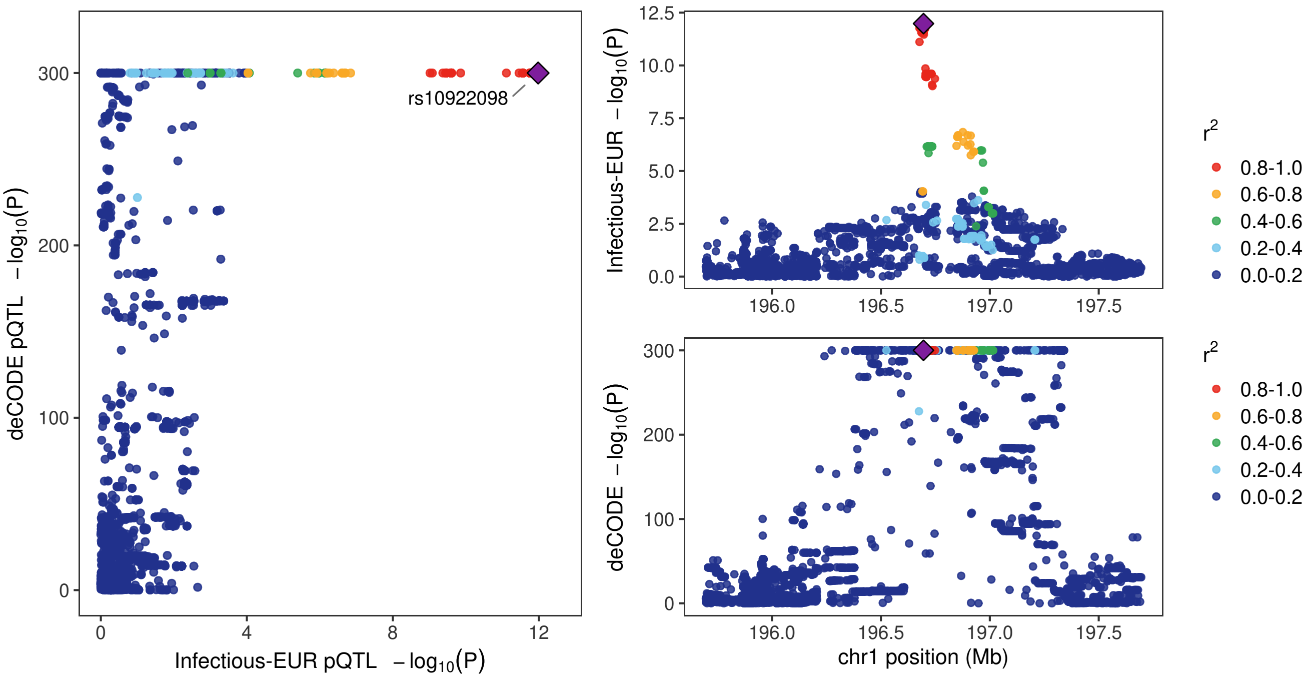

### Supplementary Figure 5. Colocalization of LCT pQTL between infectious EUR and deCODE.

**LCT — rs182549 (chr2:135,859,184) · PP.H4 = 0.992**

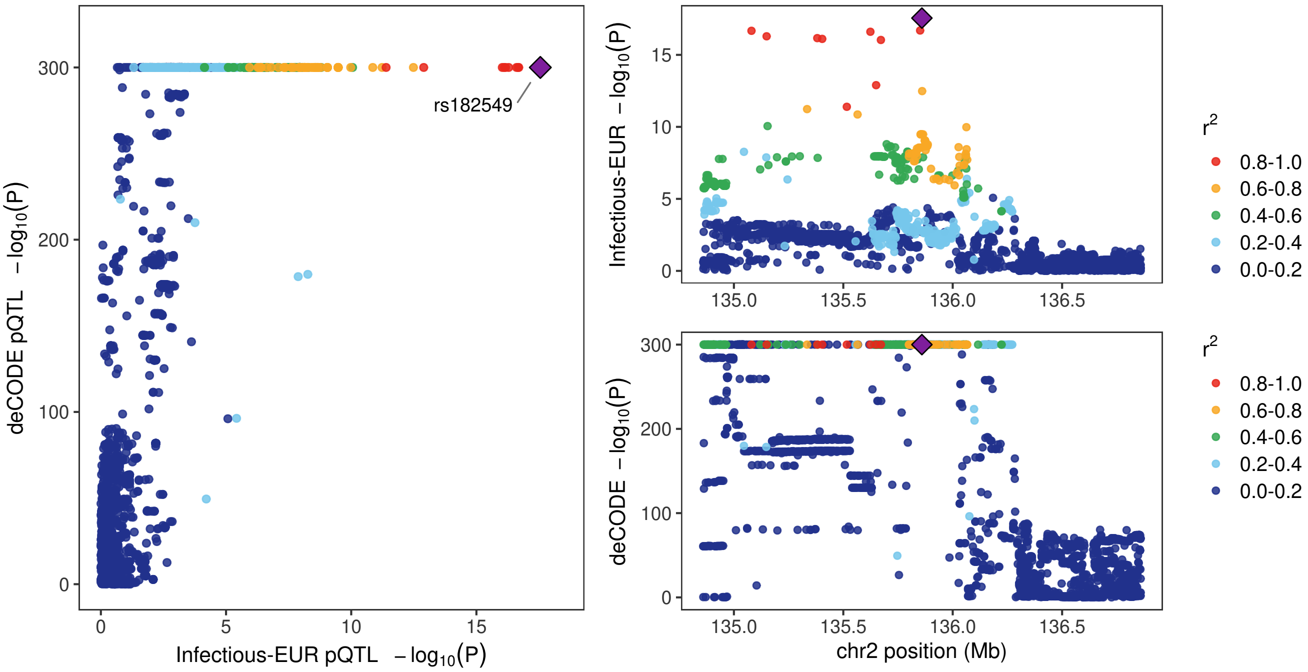

### Supplementary Figure 6. Colocalization of CRELD1 pQTL between infectious EUR and deCODE.

**CRELD1 — rs6800204 (chr3:9,953,720) · PP.H4 = 0.979**

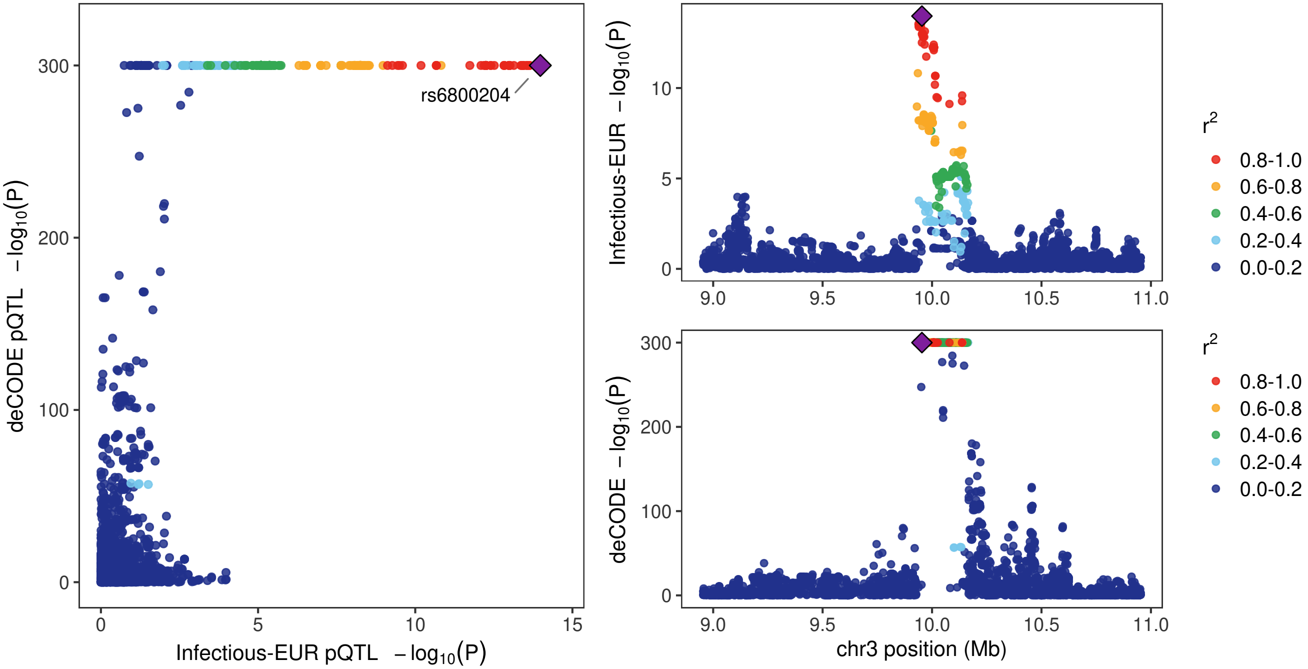

### Supplementary Figure 7. Colocalization of RARRES1 pQTL between infectious EUR and deCODE.

**RARRES1 — rs9864589 (chr3:158,712,917) · PP.H4 = 0.958**

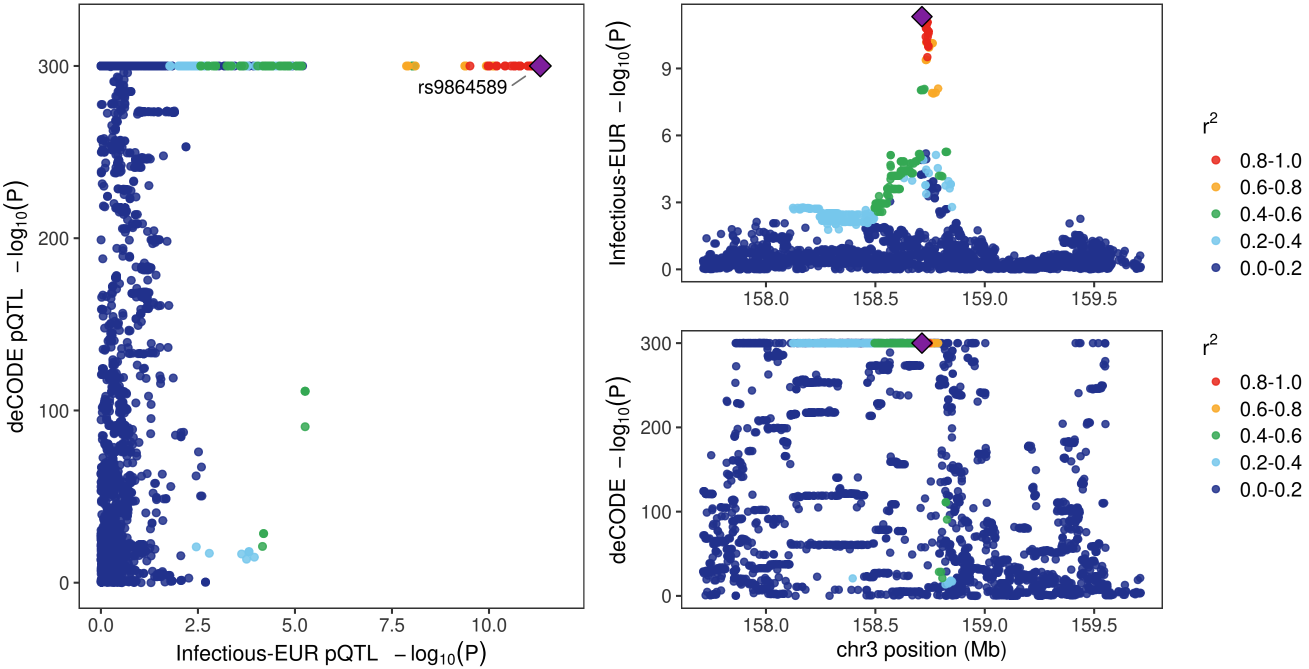

### Supplementary Figure 8. Colocalization of PDGFRB pQTL between infectious EUR and deCODE.

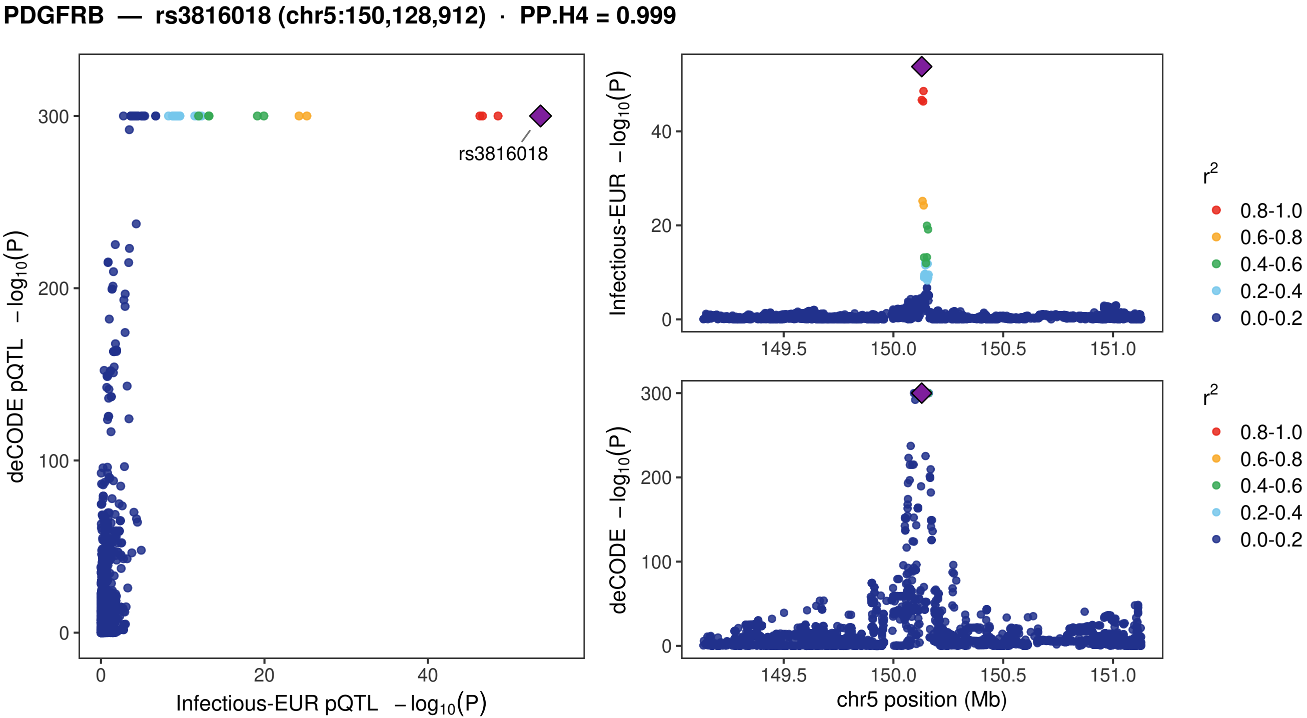

### Supplementary Figure 9. Colocalization of SDF2 pQTL between infectious EUR and deCODE.

**SDF2 — rs41560824 (chr6:31,411,266) · PP.H4 = 0.966**

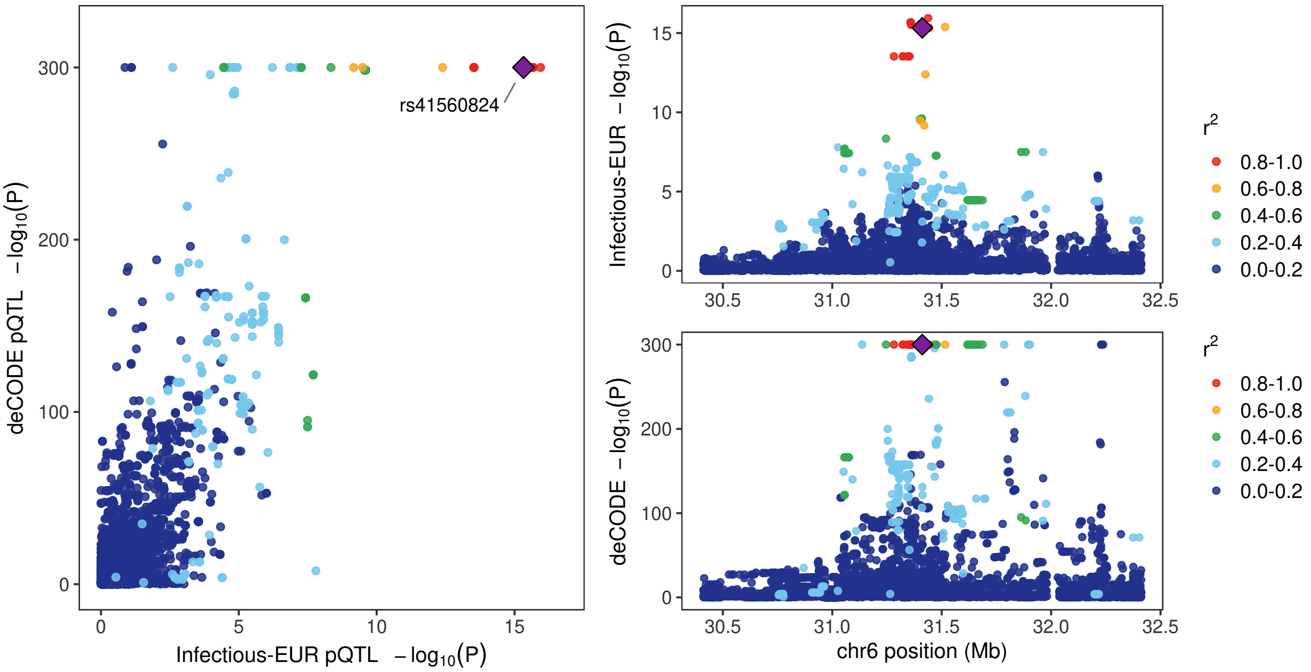

### Supplementary Figure 10. Colocalization of MDGA1 pQTL between infectious EUR and deCODE.

**MDGA1 — rs6937280 (chr6:37,704,146) · PP.H4 = 0.993**

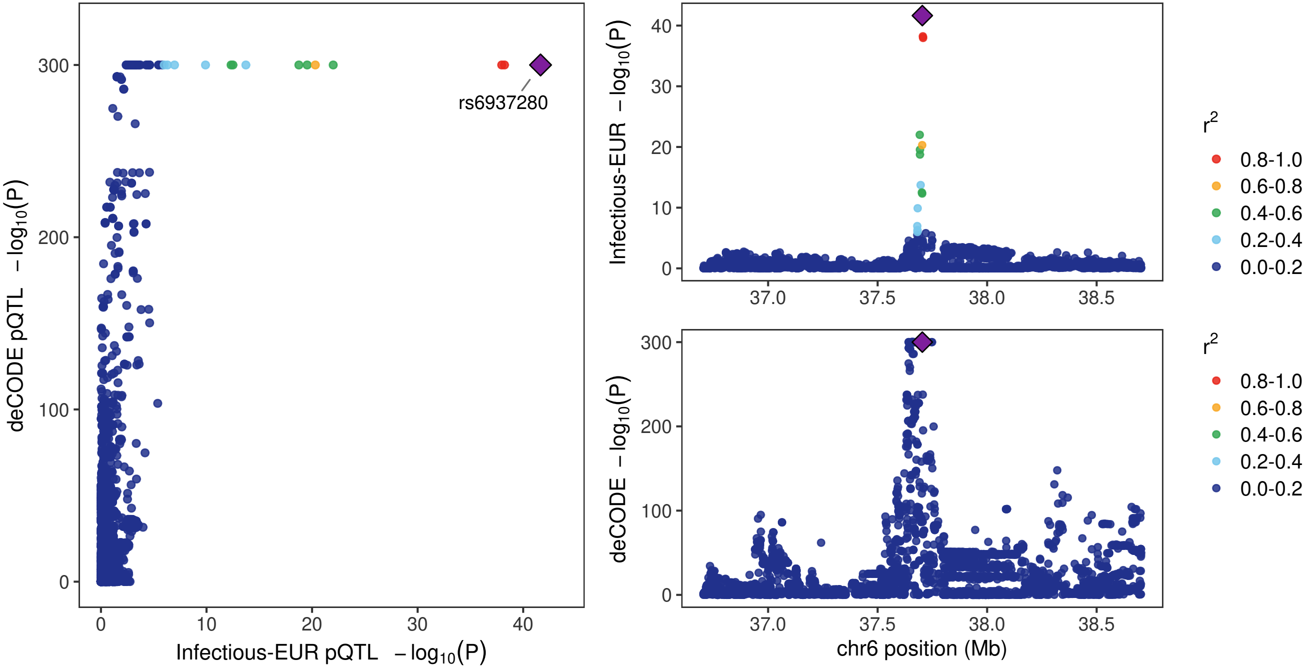

### Supplementary Figure 11. Colocalization of PILRA pQTL between infectious EUR and deCODE.

**PILRA — rs2405442 (chr7:100,373,690) · PP.H4 = 0.999**

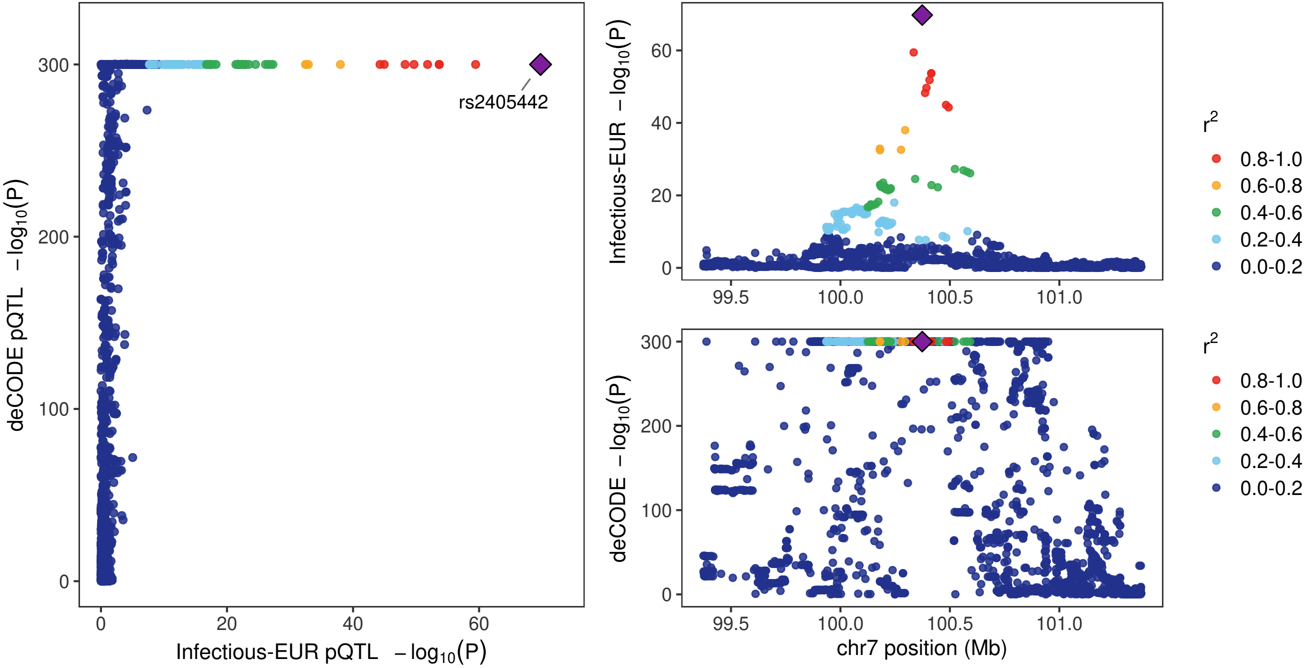

### Supplementary Figure 12. Colocalization of ABO pQTL between infectious EUR and deCODE.

**ABO — rs576123 (chr9:133,268,896) · PP.H4 = 0.999**

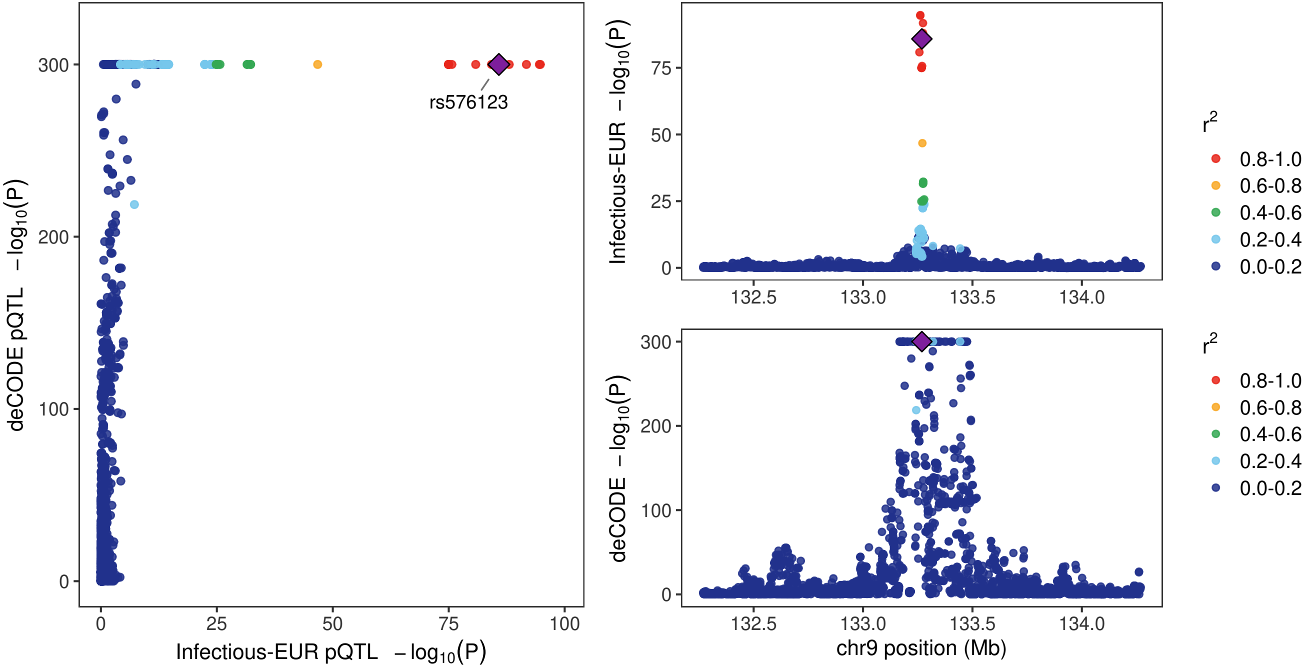

### Supplementary Figure 13. Colocalization of ALDH5A1 pQTL between infectious EUR and deCODE.

**ALDH5A1 — rs1926447 (chr13:46,055,809) · PP.H4 = 0.998**

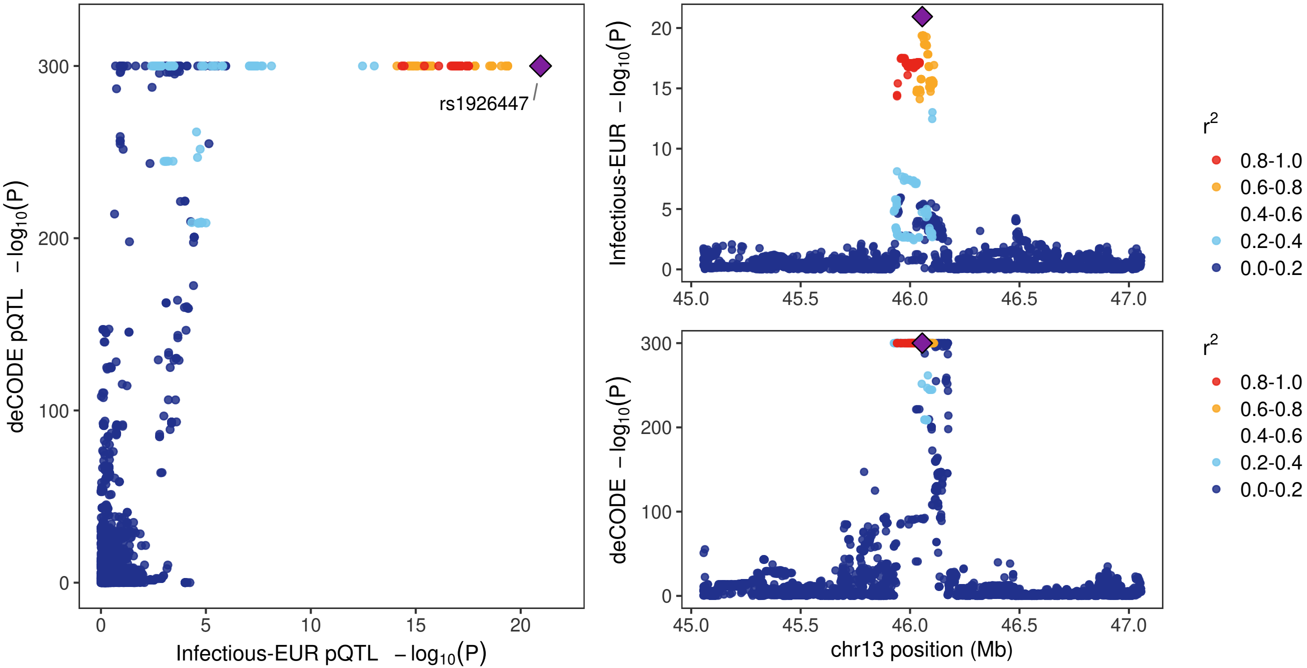

### Supplementary Figure 14. Colocalization of FUT8 pQTL between infectious EUR and deCODE.

**FUT8 — rs11158588 (chr14:65,333,158) · PP.H4 = 0.993**

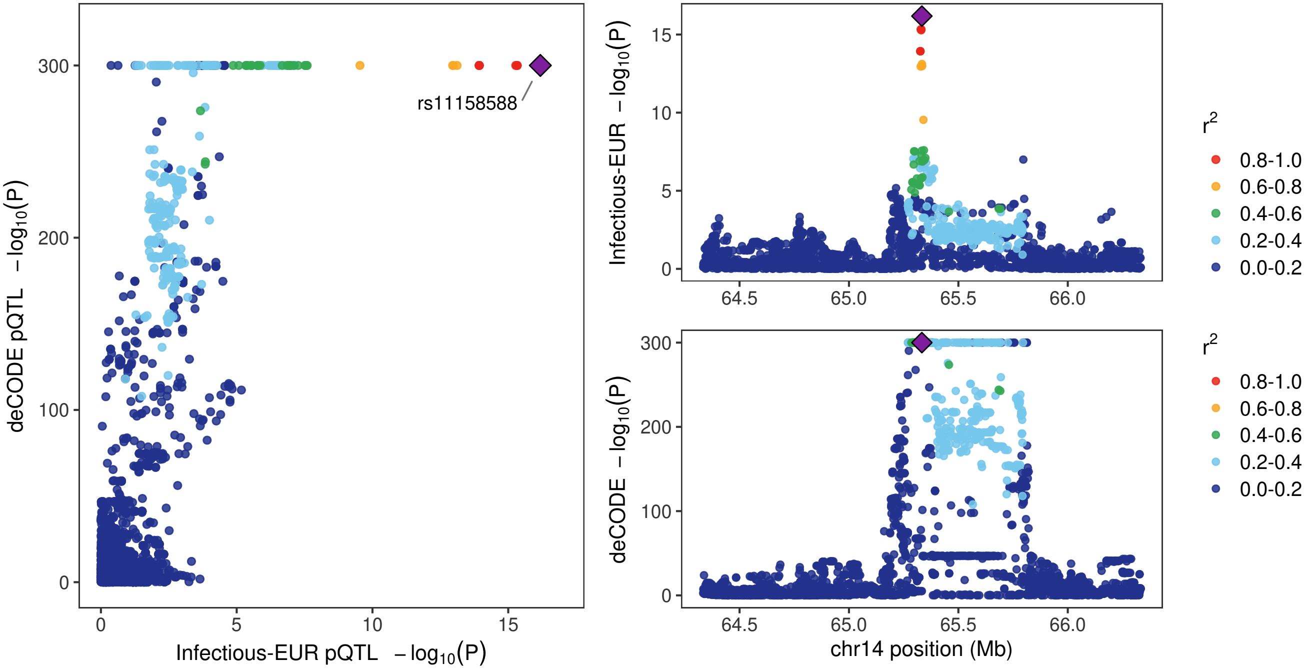

### Supplementary Figure 15. Colocalization of TPSB2 pQTL between infectious EUR and deCODE.

**TPSB2 — rs3874639 (chr16:1,244,821) · PP.H4 = 0.995**

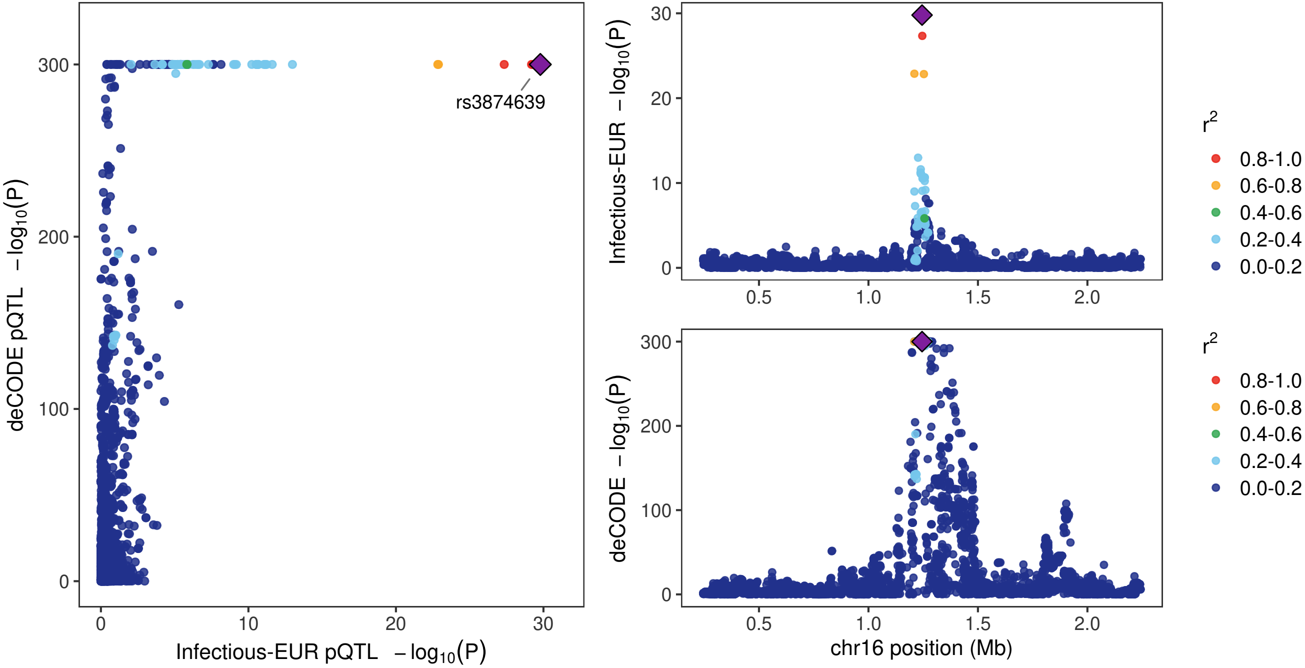

### Supplementary Figure 16. Colocalization of MAPKAPK5 pQTL between infectious EUR and deCODE.

**MAPKAPK5 — rs704 (chr17:28,367,840) · PP.H4 = 1.000**

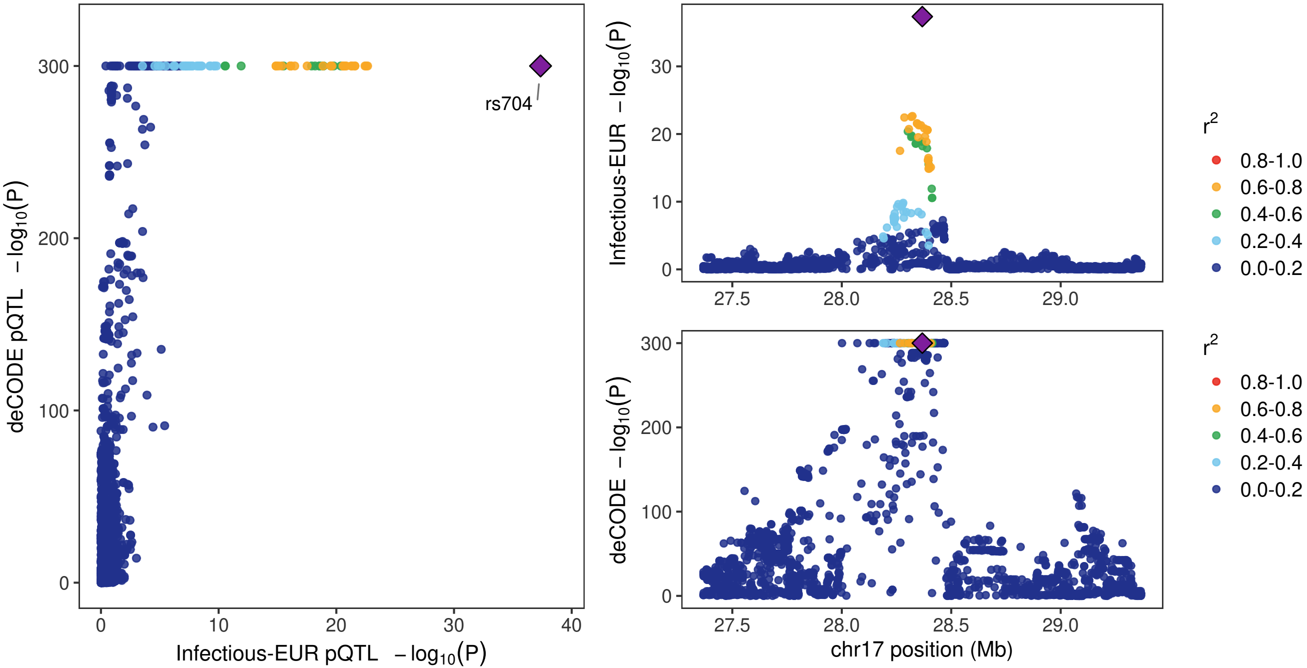

### Supplementary Figure 17. Colocalization of MINOS1 pQTL between infectious EUR and deCODE.

**MINOS1 — rs704 (chr17:28,367,840) · PP.H4 = 1.000**

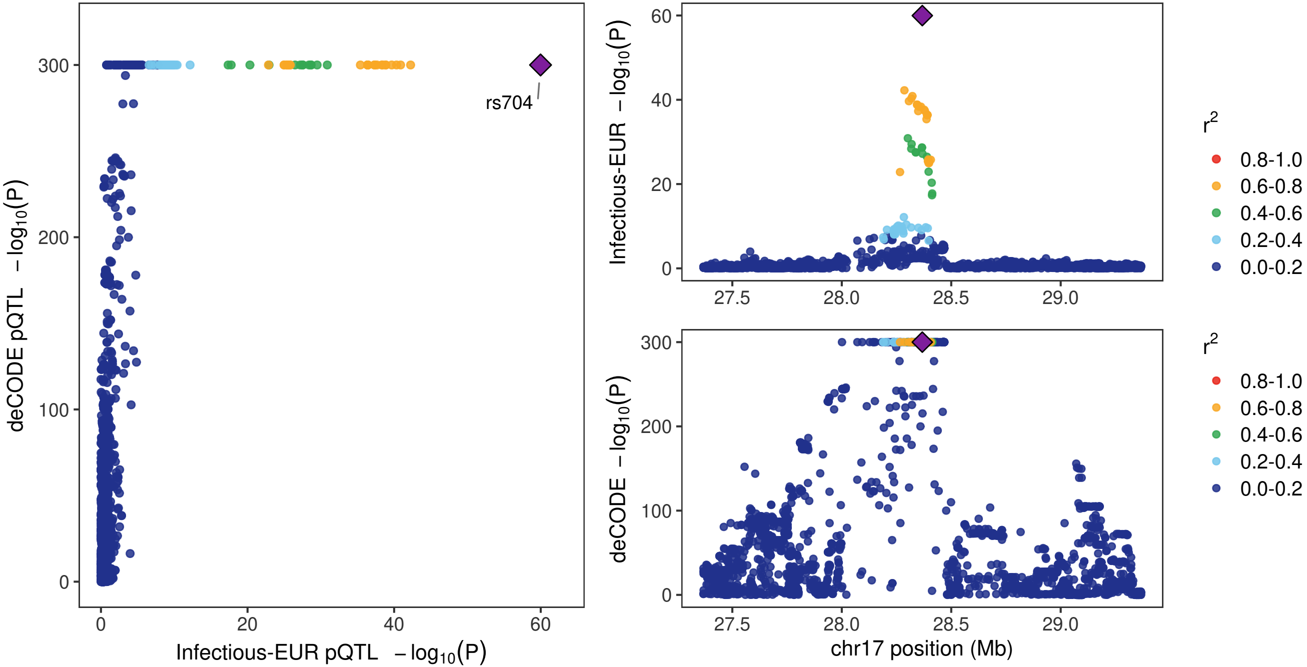

### Supplementary Figure 18. Colocalization of VTN pQTL between infectious EUR and deCODE.

**VTN — rs704 (chr17:28,367,840) · PP.H4 = 1.000**

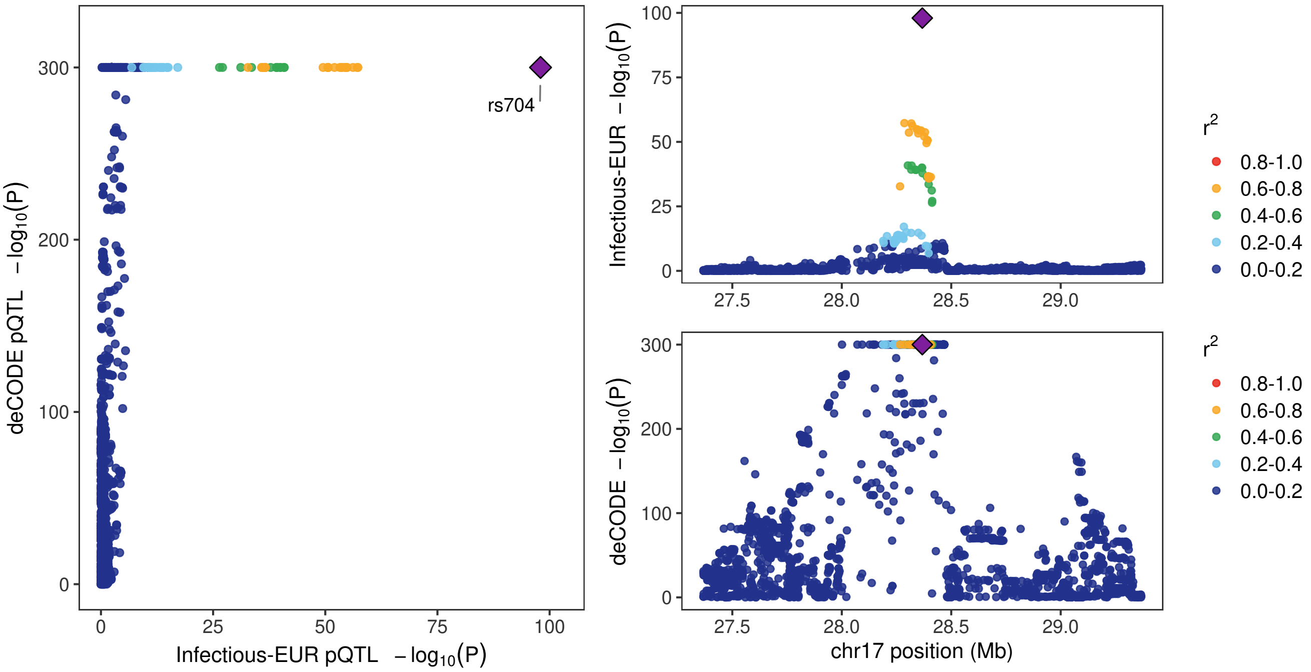

### Supplementary Figure 19. Colocalization of CCL15 pQTL between infectious EUR and deCODE.

**CCL15 — rs854624 (chr17:36,000,884) · PP.H4 = 0.997**

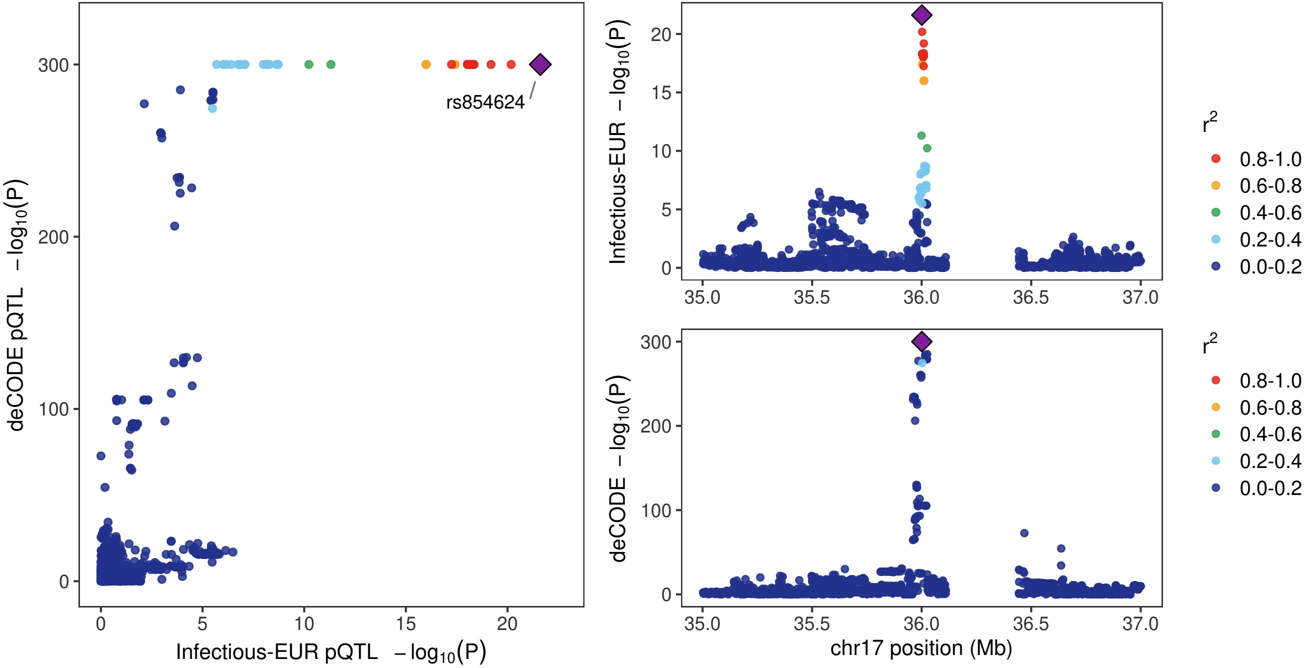

### Supplementary Figure 20. Colocalization of EBI3 pQTL between infectious EUR and deCODE.

**EBI3 — rs1045750 (chr19:4,251,072) · PP.H4 = 0.028**

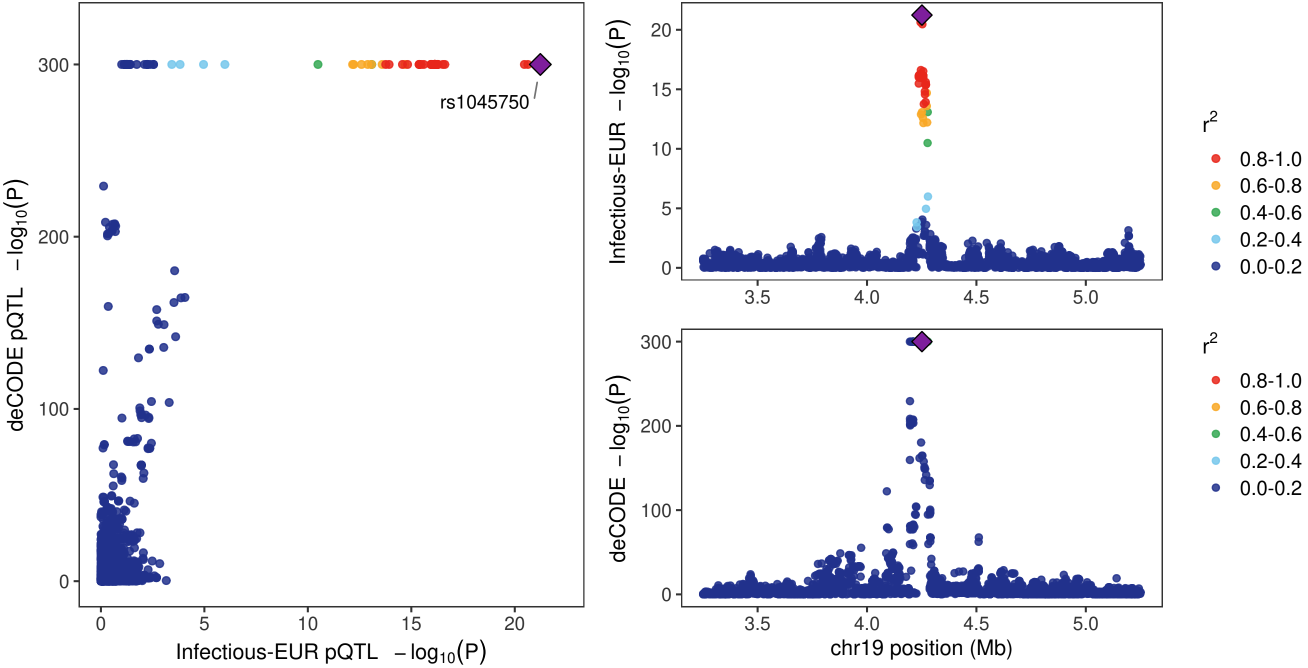

### Supplementary Figure 21. Colocalization of TCN2 pQTL between infectious EUR and deCODE.

**TCN2 — rs5753236 (chr22:30,613,833) · PP.H4 = 0.997**

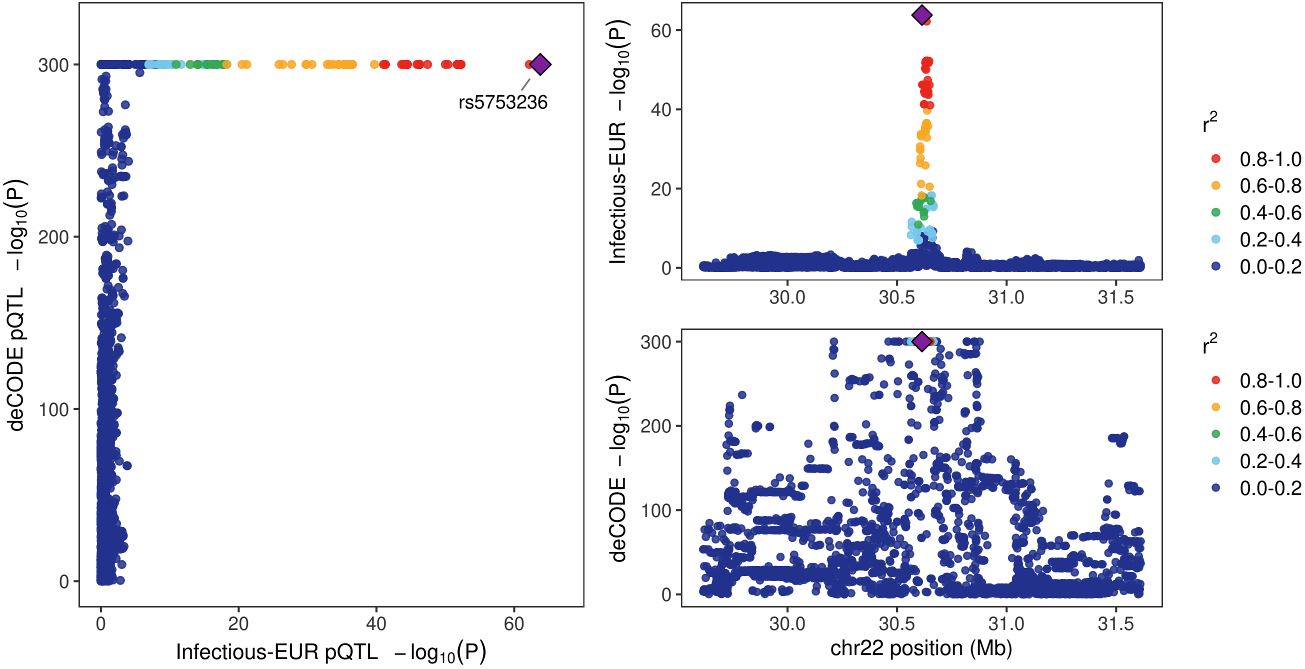
